# Organisational capacity for delivering routine childhood immunisation services in high-burden zero-dose and under-immunised districts in Ethiopia: A cross-sectional survey

**DOI:** 10.64898/2026.12.07.26369827

**Authors:** Yohannes Hailemichael, Nada Abdelmagid, Mengistu Ayenew, Amare Zewdie, Tamrat Endebu, Minyahil Tadesse Boltena, Melat Dereje, Alemseged Abdissa, Mirafe Solomon, Tahlil Ahmed, Sostine Makunja, Kaja Abbas, Daniel Drichi, Maysoon Dahab, Catherine R. McGowan

**Affiliations:** Armauer Hansen Research Institute, Ministry of Health, ALERT Compound, Zenebework, Jimma Road, Addis Ababa, 1005, Ethiopia; Department of Infectious Disease Epidemiology and International Health, Faculty of Epidemiology and Population Health, London School of Hygiene and Tropical Medicine, Keppel Street, London, WC1E 7HT, United Kingdom; Ethiopian Evidence Based Health Care Centre: A Joanna Briggs Institute’s Center of Excellence, Faculty of Public Health, Institute of Health, Jimma University, Jimma, P.O.Box 5195, Ethiopia; Save the Children, Ethiopia Country Office, Sunshine Tower #4, Addis Ababa, P.O. Box. 387, Ethiopia; Department of Infectious Disease Epidemiology and Dynamics, Faculty of Epidemiology and Population Health, London School of Hygiene and Tropical Medicine, Keppel Street, London, WC1E 7HT, United Kingdom; School of Tropical Medicine and Global Health, Nagasaki University, 1-12-4 Sakamoto, Nagasaki, 852-8523, Japan

## Abstract

**Background:** Despite recent successes in vaccination coverage, evidence suggests persistent inequities in Ethiopia, with significant subnational variation.

**Objectives:** To identify the strengths/weaknesses in point-of-care immunisation services in eight districts with high numbers of zero-dose children in Amhara, Oromia, and Somali Regions.

**Methods:** We conducted a health-facility-based cross-sectional survey comprising 68 interviews with immunisation staff, 222 exit interviews with caregivers who used vaccination services, and observations of 217 vaccination sessions.

**Results:** We conducted our study at three hospitals, 21 health centres, and 44 health posts. Across the three regions, immunisation services showed strengths and weaknesses. Immunisation was integrated with other facility-based services in two-thirds of facilities. Both fixed-site and outreach modalities were used. Caregiver satisfaction was high, ranging from 81% in Oromia to 95.8% in Amhara. However, services were frequently disrupted by staffing, transport, and funding constraints. Nearly two-thirds of facilities reported cancelling ≥1 fixed-site session in the previous three months, and 25% of caregivers reported instances of being turned away. Skilled staff shortages affected session management in 44% of facilities. Training was inconsistent, and only 43.5% of facilities in Amhara, 17.7% in Oromia, and 11.1% in Somali received a supportive supervisory visit in the preceding six months. Cold chain challenges included inadequate or nonfunctional refrigeration in half of the facilities and inadequate storage in almost two-thirds of the facilities. Vaccine stockouts were reported by half of the facilities, whilst weak forecasting affected over two-thirds. Only 18% of facilities reported activities targeting zero-dose children, and fewer than half reported good coordination with local authorities, communities and partners.

**Conclusion:** Service strengths are undermined by systemic constraints, especially staff shortages, and logistical, supply, and coordination challenges. Addressing these underlying drivers, particularly strengthening and growing the immunisation workforce, would have cascading benefits for service delivery.

## INTRODUCTION

Immunisation is one of the most effective and cost-effective public health interventions and is estimated to prevent between 3.5 and 5 million deaths annually (1, 2). In 2023, 14.5 million children had not received their first diphtheria-tetanus-pertussis vaccine (DTP1) dose (3). Typically, vaccination with DTP1 is considered a key indicator of vaccination access; children who have not received DTP1 are referred to as zero-dose (ZD) (4). Nearly 50% of vaccine-preventable deaths occur amongst ZD children (4). An additional 6.5 million children worldwide are only partially immunised – i.e. under-immunised (UI) – often defined as having not received DTP3 (3). Of the combined 21 million ZD and UI children, nearly 60% are living in just 10 countries (3). Arguably, the countries of greatest concern are those with high numbers of ZD children and low vaccination coverage. Nearly half of the ZD children living in low-income countries live in only five countries: Nigeria, the Democratic Republic of the Congo, India, Pakistan, and Ethiopia (5).

Despite recent successes in restoring vaccination coverage to pre-pandemic levels, Ethiopia’s vaccination coverage remains low, with 81% of children receiving DTP1 and 73% receiving DTP3 in 2024 (6). Recent evidence shows that childhood vaccination status in Ethiopia is influenced by maternal education, age, and marital status, the availability of vaccination cards, receipt of vitamin A, region and residence type, and household wealth (7–9). A 2022 study found the highest prevalence of ZD children in developing and pastoralist regions, conflict-affected areas, newly formed regions, and among internally displaced populations (7). Low vaccination coverage is also associated with other indicators of deprivation (4). In Ethiopia, communities with low proportionate DTP1 coverage experience other aspects of poor child health (including stunting, parasitic infections) and are home to large numbers of children at risk of negative health outcomes (e.g. sleeping without an insecticide-treated bed net) (10). In Ethiopia, and in other low and middle-income countries (LMICs), low DTP1 coverage is strongly correlated with high under-5 mortality (10).

Evidence suggests that persistent inequities in immunisation coverage in Ethiopia are driven by both supply– and demand-side barriers. Based on performance up to 2019, Ethiopia is projected to fall short of its target of 75% full basic immunisation coverage (11). A 2018 review identified ongoing issues, including poor vaccine storage, stockouts, service interruptions, weak defaulter tracing, low community engagement, and poor documentation (12). Nationwide qualitative studies have also highlighted barriers, including inaccessible services, negative interactions with staff, inconvenient service hours, long waiting times, inadequate communication, and rigid procedures such as mandatory vaccination cards (13, 14). Misinformation, fear of side effects, and negative perceptions of vaccines remain common, particularly in Oromia (15). Overall, national analyses indicate that supply and demand barriers vary widely across regions, underscoring the need for more context-specific evidence.

Improving the quality of immunisation services is a key step in increasing vaccination coverage and reducing drop-out in Ethiopia. Vaccination services, “…must be of sufficient quality to respond to the needs of the local communities they serve, building relationships of trust to generate resilient demand and sustain equitable coverage” (16). Quality vaccination services are: effective, safe, people-centred, timely, equitable, integrated, and efficient (16). We assessed the strengths and weaknesses of point-of-care immunisation services, from the perspective of health workers and care givers, as well as through observations of vaccination services, in eight districts from three regions in Ethiopia, characterised by high numbers of ZD children. This is to provide context specific evidence to inform the design and development of interventions to improve equitable vaccination coverage in Ethiopia (17).

## METHODS

The study was carried out to inform the design and development of interventions to reduce the number of ZD and UI children. We carried out an immunisation assessment, in line with the WHO guide for conducting an Expanded Programme on Immunisation (EPI) Review (18). Our methods comprised interviews with vaccination staff, exit interviews with caregivers who used vaccination services, and observations of vaccination sessions. Though the WHO EPI review guidelines also include national, sub-national and district-level assessments, these were not included in this assessment – national, sub-national and district-level actors were interviewed as part of separate research activities.

### Study area and setting

The study settings correspond to planned intervention sites in Amhara, Oromia, and Somali Regions. A 2022 vaccination coverage study estimated full immunisation coverage amongst children aged 12 to 23 months of 71.8% in Amhara, 63.8% in Oromia, and 60.5% in the Somali region (19). Despite similarly low vaccination coverage, the selected regions differ culturally and in their predominant livelihood strategies (i.e., pastoralism vs agrarian); the Somali region is home to a sizable pastoral community, with over 85% of residents classified as nomadic. The study was conducted in March 30 and April 16, 2024 in Wadila and Dehana districts in Amhara; the Saweyna and Guradamole districts in Oromia; and the Fik, Tuliguled, Harshin, and Shilabo districts in the Somali region (see **Figure 1**). In total, there are three hospitals, 32 health centres, and 185 health posts amongst the eight districts.

**Figure 1.**
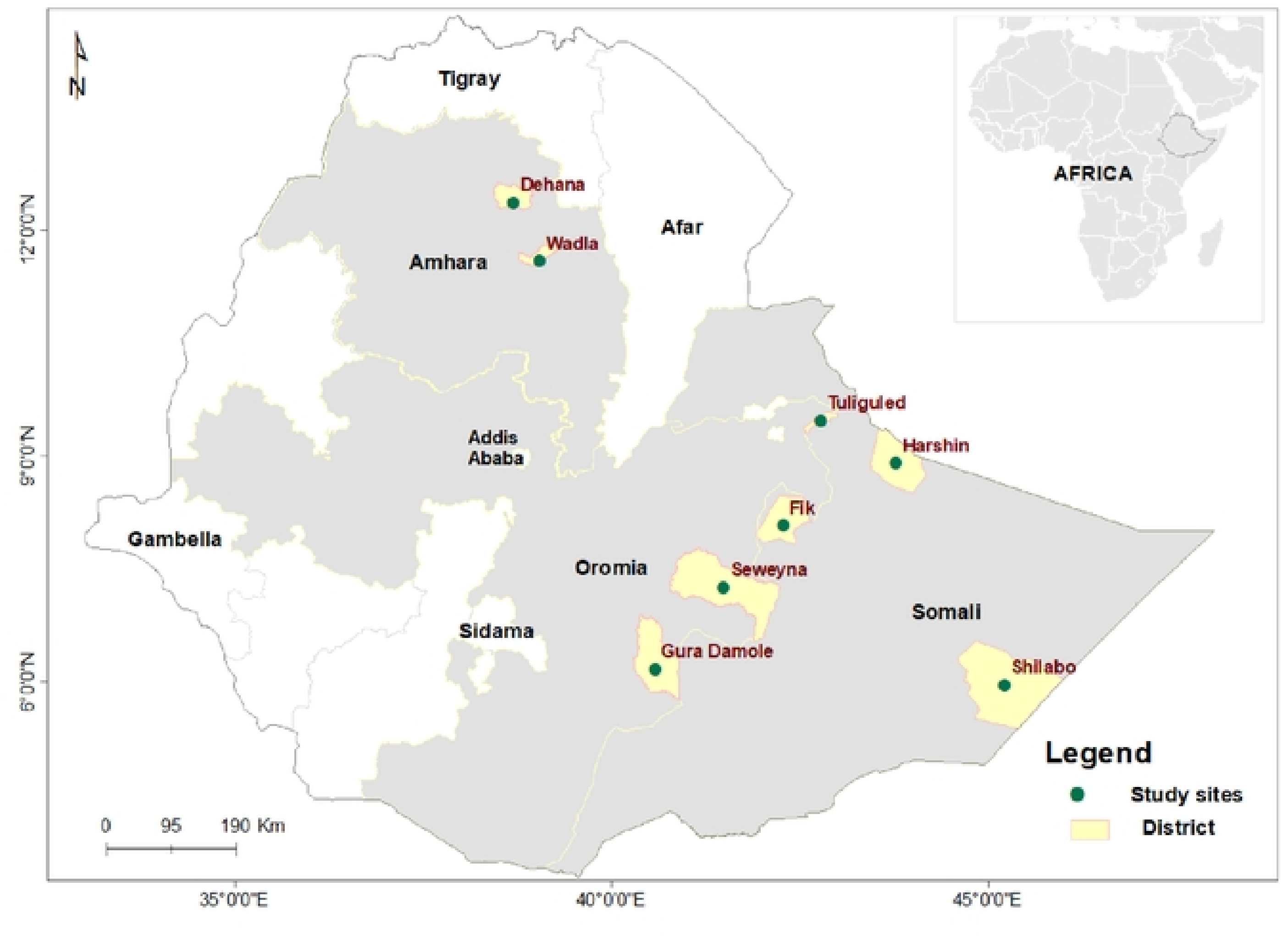
Geographical locations of study sites.

### Study design, sample size, and sampling technique

We used a cross-sectional study design. There are three hospitals within the study districts (two in Amhara, and one in Somali region); all three were included in the study. We used a stratified sampling technique to select the health centres and health posts for inclusion in the study. The sample of facilities per district was allocated using probability proportional to size. We used a simple random sampling technique to select health facilities from within each stratum. We collected data from three hospitals, 21 health centres, and 44 health posts across the study sites (see **Figure 2**). Sample size was based on the proportion of facilities with the attribute of interest (i.e. child immunisation services): 90% for health posts and 95% for health centres (20) with a 95% confidence interval, 10% margin of error, and a design effect of 1.5.

**Figure 2.**
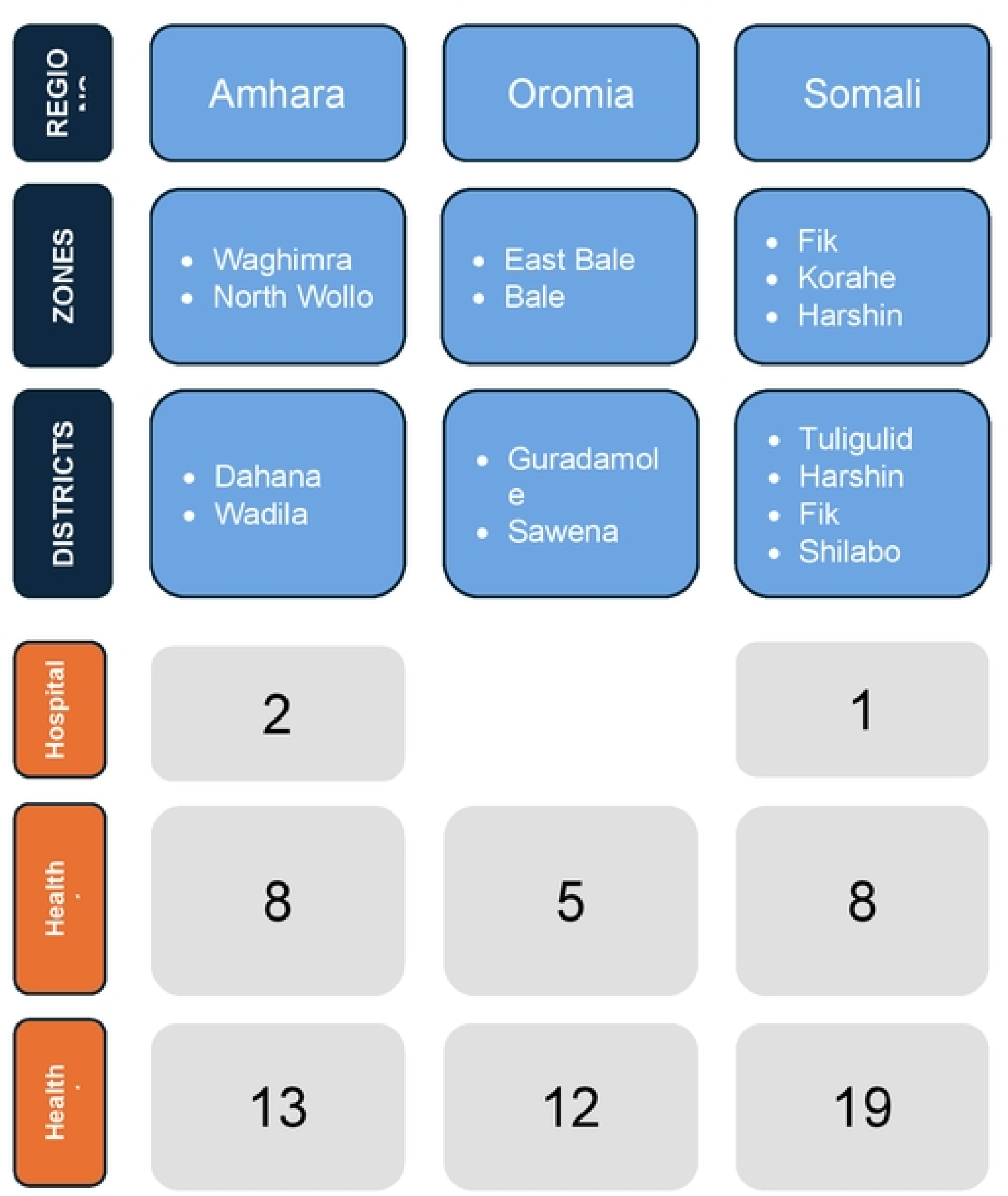
Location of selected hospitals, health centres, and health posts across the study sites.

### Study population

Immunization staff from selected facilities were invited to participate in the facility assessment, provided they had a role in childhood vaccination. Three to five caregivers (at least one of whom was <18 years of age to ensure representation from young mothers) who brought their child to a study facility for vaccination services were invited to participate in an exit interview. We observed vaccination of between three and five children at each facility. Recruitment numbers per facility were based on the recommended sample in the WHO guide for conducting an EPI review (18).

### Data collection tool

The data were collected using adapted WHO EPI review questionnaires, which contain structured and semi-structured questions, as well as observation checklists (18). All questionnaires were translated into Amharic, Somali, and Afaan Oromo. The data collection instruments were: interview guide with structured and semi-structured questions (adapted from WHO EPI review questionnaire 4.A), exit interviews with caregivers (adapted from questionnaire 4.B), and vaccination session observation checklist (adapted from questionnaire 4.C).

### Data collection technique, quality assurance and analysis

Data were collected by 24 trained researchers who were fluent in the languages used by communities accessing our study sites. We pre-tested all questionnaires at health facilities not included in the study. Data were collected using a paper questionnaire, entered into tablets, and sent to a secure server via the REDCap (13.10.1) web application. Study supervisors regularly conducted consistency checks on the data and led daily debriefings with the data collection teams. In practice, skip patterns were not always applied consistently. In some cases, respondents were asked follow-up questions that did not apply to them, whilst in other instances, eligible respondents were inadvertently skipped. Consequently, the denominator varies across certain indicators, reflecting only those for whom a valid response was recorded. Data were cleaned, checked for completeness and correctness, and exported to STATA (Stata Statistical Software: Release 17. College Station, TX: StataCorp LLC). We used descriptive statistics to summarise the data. See **Supplementary Materials** for the Strengthening the Reporting of Observational Studies in Epidemiology (STROBE) checklist (21). We report our findings against the seven basic WHO EPI review topics: 1) programme management and financing; 2) human resources management; 3) vaccine supply; 4) service delivery; 5) immunisation coverage and adverse event following immunisation (AEFI) monitoring; 6) disease surveillance; and 7) demand generation (18).

### Ethical clearance

The study obtained ethical approvals from the Armauer Hansen Research Institute (AHRI) Institutional Ethics Review Board (PO-08-24) and the London School of Hygiene and Tropical Medicine (LSHTM) Observational Ethics Committee (29802). Letters of support were also obtained from the Ethiopian Federal Ministry of Health; the Amhara, Oromia, and Somali Regional Health Bureaus; and the Amhara Public Health Institute. Study information was communicated to participants verbally, in the local language. Written informed consent was obtained from all participants. During the observation sessions, the study team were instructed not to interfere or otherwise get in the way of vaccination activities. Question 2 in Annex 4. C aims to collect information about missed opportunities: the observer is asked to document whether or not the child received appropriate vaccines, and is instructed to confirm what vaccines the child should be receiving by asking the child’s age and/or checking the home-based record/immunisation card (18). In situations where a child was not provided with all age-appropriate vaccines, the study team would inform the health worker to ensure the health worker was aware of this.

## RESULTS

Sixty-eight facilities are included in the analysis (see **Supplementary Materials**). We conducted 68 interviews with immunisation staff, 222 exit interviews with caregivers who used vaccination services, and observed 217 vaccination sessions. The majority of the findings below are based on the accounts of interviewed health workers; only a few aspects of their accounts were verified by data collectors (supervision visit records; correct calculation of vaccination coverage and dropout rate; condition of vaccine stock, its storage conditions, and refrigerators). However, the results under “service delivery” also include findings from exit interviews with caregivers who used vaccination services and observations of vaccination sessions.

### 1. Program management and financing

#### Field guides and microplans

An immunisation field guide is a tool for planning and implementing supplementary immunisation activities (a.k.a. mass vaccination campaigns). Whilst two-thirds (61.8%, n=42/68) of respondents indicated that a field guide was present at their facility, its use was inconsistent (see **Table 1**). Most respondents in Amhara (n=7/23,(63.6%)) and Oromia (n=4/17,(66.7%)) felt that the guide was useful and used it regularly, whilst two-thirds of respondents in the Somali Region (n=15/25, 60.0%,) either found the guide useful but did not follow it, or felt it was not useful. Overall, field guides were found to be of variable quality and just under a third of respondents who had a field guide at their facilities (n=13/42, (31.0%) deemed them to be concise, clear, and well-developed.

**Table 1.** Programme management and financing.

|  |  | **Amhara (n=23)** |  | **Oromia (n=17)** |  | **Somali (n=28)** |  | **Total (n=68)** |  |
|  |  | # | % | # | % | # | % | # | % |
|---|---|---|---|---|---|---|---|---|---|
| Immunisation field guide/job guide is available | Yes | 11 | 47.8 | 6 | 35.3 | 25 | 89.3 | 42 | 61.8 |
|  | No | 12 | 52.2 | 9 | 52.9 | 3 | 10.7 | 24 | 35.3 |
|  | Don’t know | 0 | 0 | 2 | 11.8 | 0 | 0 | 2 | 2.9 |
| Use of immunisation guide | Useful - and regularly used | 7 | 63.6 | 4 | 66.7 | 9 | 36.0 | 20 | 47.6 |
|  | Useful - not used/followed | 3 | 27.3 | 1 | 16.7 | 15 | 60.0 | 19 | 45.2 |
|  | Not useful - not contextual/not practical | 1 | 9.1 | 1 | 16.7 | 1 | 4.0 | 3 | 7.1 |
| Quality of the immunisation guide | Concise/clear and well developed | 2 | 18.2 | 2 | 33.3 | 9 | 36.0 | 13 | 31.0 |
|  | Not user friendly/not clear | 4 | 36.4 | 3 | 50.0 | 11 | 44.0 | 18 | 42.9 |
|  | Outdated/needs updating | 3 | 27.3 | 0 | 0.0 | 5 | 20.0 | 8 | 19.1 |
|  | Don't know | 2 | 18.2 | 1 | 16.7 | 0 | 0.0 | 3 | 7.1 |
| *An up-to-date and clear immunisation schedule is available | Yes | 8 | 66.7 | 7 | 77.8 | 2 | 66.7 | 17 | 70.8 |
|  | No | 4 | 33.3 | 2 | 22.2 | 1 | 33.3 | 7 | 29.2 |
| High quality and up-to-date microplan is available† | Yes | 19 | 82.6 | 14 | 82.4 | 12 | 42.9 | 45 | 61.2 |
|  | Partially | 2 | 8.7 | 2 | 11.8 | 6 | 21.4 | 10 | 14.7 |
|  | No | 2 | 8.7 | 1 | 5.8 | 10 | 35.7 | 13 | 19.1 |
| *Facility is using the microplan | Yes | 10 | 52.6 | 4 | 28.6 | 3 | 25.0 | 17 | 37.8 |
|  | Partial /irregular | 6 | 31.6 | 10 | 71.4 | 9 | 75.0 | 25 | 55.6 |
|  | No | 3 | 15.8 | 0 | 0.0 | 0 | 0.0 | 3 | 6.7 |
| Immunisation sessions were cancelled in the past 12 months before the survey | Yes | 9 | 39.1 | 6 | 35.3 | 9 | 32.1 | 24 | 35.3 |
|  | No | 10 | 43.5 | 11 | 64.7 | 19 | 67.9 | 40 | 58.8 |
|  | Don’t know | 4 | 17.4 | 0 | 0.0 | 0 | 0.0 | 4 | 5.9 |
| Budget is available to cover and conduct immunisation activities | Yes - all covered | 0 | 0.0 | 0 | 0.0 | 0 | 0.0 | 0 | 0.0 |
|  | Partial - some covered | 1 | 4.4 | 1 | 5.9 | 2 | 7.1 | 4 | 5.9 |
|  | No | 19 | 82.6 | 15 | 88.2 | 26 | 92.9 | 60 | 88.2 |
|  | Don’t know | 3 | 13.0 | 1 | 5.9 | 0 | 0.0 | 4 | 5.9 |
| Non-governmental organisation support for immunisation activities | Yes | 0 | 0.0 | 12 | 70.6 | 1 | 3.6 | 13 | 19.1 |
|  | No | 23 | 100 | 5 | 29.4 | 27 | 96.4 | 55 | 80.9 |
|  | Don’t know | 0 | 0.0 | 0 | 0.0 | 0 | 0.0 | 0 | 0.0 |
| Organised community groups supporting immunisation | Yes | 14 | 60.9 | 1 | 25.0 | 7 | 26.9 | 22 | 41.5 |
|  | No | 9 | 39.1 | 3 | 75.0 | 18 | 69.2 | 30 | 56.6 |
|  | Don’t know | 0 | 0.0 | 0 | 0.0 | 1 | 3.6 | 1 | 1.9 |

\* Only those facilities who responded ‘no’ to ‘Immunisation field guide/job guide is available’. And those who reported microplan is available
†A high-quality vaccination microplan, per WHO guidance, clearly defines target populations, service delivery strategies, logistics and staffing needs, and community engagement and monitoring arrangements to ensure equitable and effective immunisation coverage.

Microplanning is a process that involves identifying all eligible children and priority communities, addressing both supply and demand barriers, and using this information to develop workplans. Microplans are important tools for increasing vaccination coverage particularly in diverse or remote communities, or when uptake is poor. Most respondents in Amhara (n=19/23 (82.6%) and Oromia (n=14/17 (82.4%) reported having a high quality and up to date microplan; however, this figure dropped to n=12/28 (42.7%) for Somali Region. The use of microplans differed across regions but overall respondents most often reported that microplans were not used regularly. Among those who reported having microplans, staff in Amhara (n=6/19 (31.6%)), in Oromia (n=10/14 (71.4%)), and in Somali (n=9/12 (75.0%)) reported using microplanning partially, or irregularly, to support their immunisation activities.

#### Budgeting and financing

A detailed budget for carrying out immunisation activities was present in few of the surveyed facilities. No budget was available in 82.6% (n=19/23) of facilities in Amhara, 88.2% (n=15/17) in Oromia, and 92.9% (n= 26/28) in Somali. In the 12 months preceding the survey critical immunisation programme activities had been cancelled in 39.1% (n=9/23) of facilities in Amhara, 35.3% (n=6/17) in Oromia, and 32.1% (n=6/17) in Somali.

#### Support from other actors

All of the surveyed facilities in Amhara, and nearly all of the facilities (n=27/28, 94.6%) in Somali reported not receiving support from non-governmental organisation (NGOs). However, most facilities in Oromia (n=12/17, 70.1%) were receiving support for immunisation from at least one NGO (the most commonly referenced mode of support in Oromia were service delivery, and logistics).

Despite reporting receiving no NGO support, 60.9% (n=14/23) facilities in Amhara indicated that they were receiving support from local community groups (support included advocacy, support with fixed site/outreach sessions, defaulter tracking, and health promotion). In Somali, 26.9% (n=7/26) of facilities reported receiving community group support (support included advocacy, and support for both fixed and outreach sessions).

### 2. Human resources management

Respondents were also asked to indicate on which topics they had been trained in the previous two years. Training was inconsistent in Amhara where only about a quarter of staff had received training on any single training topic in the previous two years (see **Table 2**); training in detection and management of AEFIs was particularly low with only three of the 23 (13.0%) facilities reporting having received AEFI training in the previous two years. Similarly, only three (13.0%) of the facilities in Amhara reported having received training in communication skills and demand generation. In Oromia most facilities reported receiving training in immunisation practice on new vaccines (n=14/17, 82.0%) and immunisation in practice (n=13/17, 76.5%) at some point over the previous two years; however, relatively few facilities in Oromia indicated having received training in AEFIs (n=4/17, 23.5%), communication skills, demand generation (n=1/17 (5.9%), and optimisation of service delivery n=2/17(11.8%). Training in the Somali Region was also inconsistent but followed a similar pattern to that of Oromia with few facilities (n=3/27, 11.1%) reporting having received training in AEFIs, cold chain and vaccine management (n=7/27, 25.9%), and optimisation of service delivery; and only two facilities (n=2/27, 7.4%) reporting having received training in communication skills and demand generation, and data management and use of data. Facilities were also asked to report their specific training needs; overall the most commonly identified training needs were immunisation practice on new vaccines (n=32/67, 47.8%), immunisation in practice (n=26/67, 38.8%), micro-planning (n=17/67, 25.4%), and cold chain and vaccine management (n=16/67, 23.9%). Training needs disaggregated by region are presented in **Table 2**.

**Table 2.** Human resources management.

|  |  | **Amhara<br>(n=23)** |  | **Oromia<br>(n=17)** |  | **<sup>†</sup>Somali<br>(n=27)** |  | **Total<br>(n=67)** |  |
|  |  | # | % | # | % | # | % | # | % |
|---|---|---|---|---|---|---|---|---|---|
| *Type of training received in the past two years | Microplanning | 5 | 21.5 | 6 | 35.3 | 6 | 22.2 | 17 | 25.4 |
|  | Immunisation practice/new vaccines | 7 | 30.4 | 14 | 82.4 | 11 | 40.7 | 32 | 47.8 |
|  | Immunisation in Practice | 6 | 26.1 | 13 | 76.5 | 7 | 25.9 | 26 | 38.8 |
|  | Optimising service delivery | 4 | 17.4 | 2 | 11.8 | 3 | 11.1 | 9 | 13.4 |
|  | Cold chain, vaccine management | 6 | 26.1 | 7 | 41.2 | 3 | 11.1 | 16 | 23.9 |
|  | Data management & use | 6 | 26.1 | 4 | 23.5 | 2 | 7.4 | 12 | 17.9 |
|  | Communication/ Demand | 3 | 13.0 | 1 | 5.9 | 2 | 7.4 | 6 | 9.0 |
|  | Surveillance/AEFI | 3 | 13.0 | 4 | 23.5 | 3 | 11.1 | 10 | 14.9 |
|  | Others | 5 | 21.4 | 0 | 0.0 | 7 | 25.9 | 12 | 17.9 |
|  | Don’t know | 4 | 17.4 | 0 | 0.0 | 2 | 7.4 | 6 | 9.0 |
| *Specific training needs | Micro-planning | 19 | 82.6 | 11 | 64.7 | 9 | 32.1 | 39 | 57. 4 |
|  | Immunisation practice/new vaccines | 20 | 87.0 | 9 | 52.9 | 16 | 57.1 | 45 | 66.2 |
|  | Immunisation in practice (IIP) | 19 | 82.6 | 9 | 52.9 | 16 | 57.1 | 44 | 64.7 |
|  | Optimising service delivery | 17 | 73.9 | 12 | 70.6 | 19 | 67.9 | 48 | 70.6 |
|  | Cold chain, vaccine management | 18 | 78.3 | 14 | 82.4 | 16 | 57.1 | 48 | 70.6 |
|  | Data management & use | 16 | 69.6 | 16 | 94.1 | 16 | 57.1 | 48 | 70.6 |
|  | Communication/ demand | 17 | 73.9 | 14 | 82.4 | 7 | 25.0 | 38 | 55.9 |
|  | Surveillance/AEFI | 20 | 87.0 | 12 | 70.6 | 9 | 32.1 | 41 | 60.3 |
|  | Other | 1 | 4.3 | 2 | 11.7 | 0 | 0.0 | 3 | 4.4 |
| Reported Supervisory visit in the last six months before the survey | No visit | 10 | 43.5 | 3 | 17.7 | 3 | 11.1 | 16 | 23.9 |
|  | One visit | 4 | 17.4 | 7 | 41.2 | 13 | 48.5 | 24 | 35.8 |
|  | More than one visit | 9 | 39.1 | 7 | 41.2 | 11 | 40.7 | 27 | 40.3 |

\* Respondents were able to provide more than one response to this question
† One response from Somali Region is missing as the respondent refused/not willing to respond to these questions.

Supportive supervision, defined by WHO as, “…a process of helping staff to improve their own work performance continuously [and is] an opportunity to improve the knowledge and skills of health staff” (<u>22, p. 1</u>). The WHO recommends at least two visits per year to each health facility (22). In Amhara less than half (n=10/23, 43.5%) of facilities had received a supportive supervision visit at some point in the preceding six months. In Oromia and Somali only 17.7% (n=3/17) and 11.1% (n=3/27) facilities, respectively, had received a visit in the six months prior to the survey.

Information on staff sufficiency for specific functions of immunization service delivery is presented in the relevant sections below.

### 3. Vaccine supply, quality, logistics

Facilities were also asked to report on aspects of vaccine supply, quality, and logistics. Across all facilities only 37.3% (n=25/67) reported having a dedicated, trained staff member in place who was responsible for vaccine supply and management (see **Table 3**). Health facility cold storage was deemed sufficient (in terms of both function and space) in about a third (n=25/67, 37.3%) of surveyed facilities. Half of the surveyed facilities reported having an adequate and functional refrigerator (n=33/67, 49.3%); whilst only a third of facilities in Amhara (n=7/23, 30.4%) and Oromia (n=6/17, 35.3%) reported having an adequate and functional refrigerator. Less than half of facilities reported having a functional cold box (n=27/67, 40.3%), and a vaccine carrier (n=32/67, 47.7%). Only a third of facilities (n=23/67, 34.3%) believed their waste management practices to be sufficient.

**Table 3.**
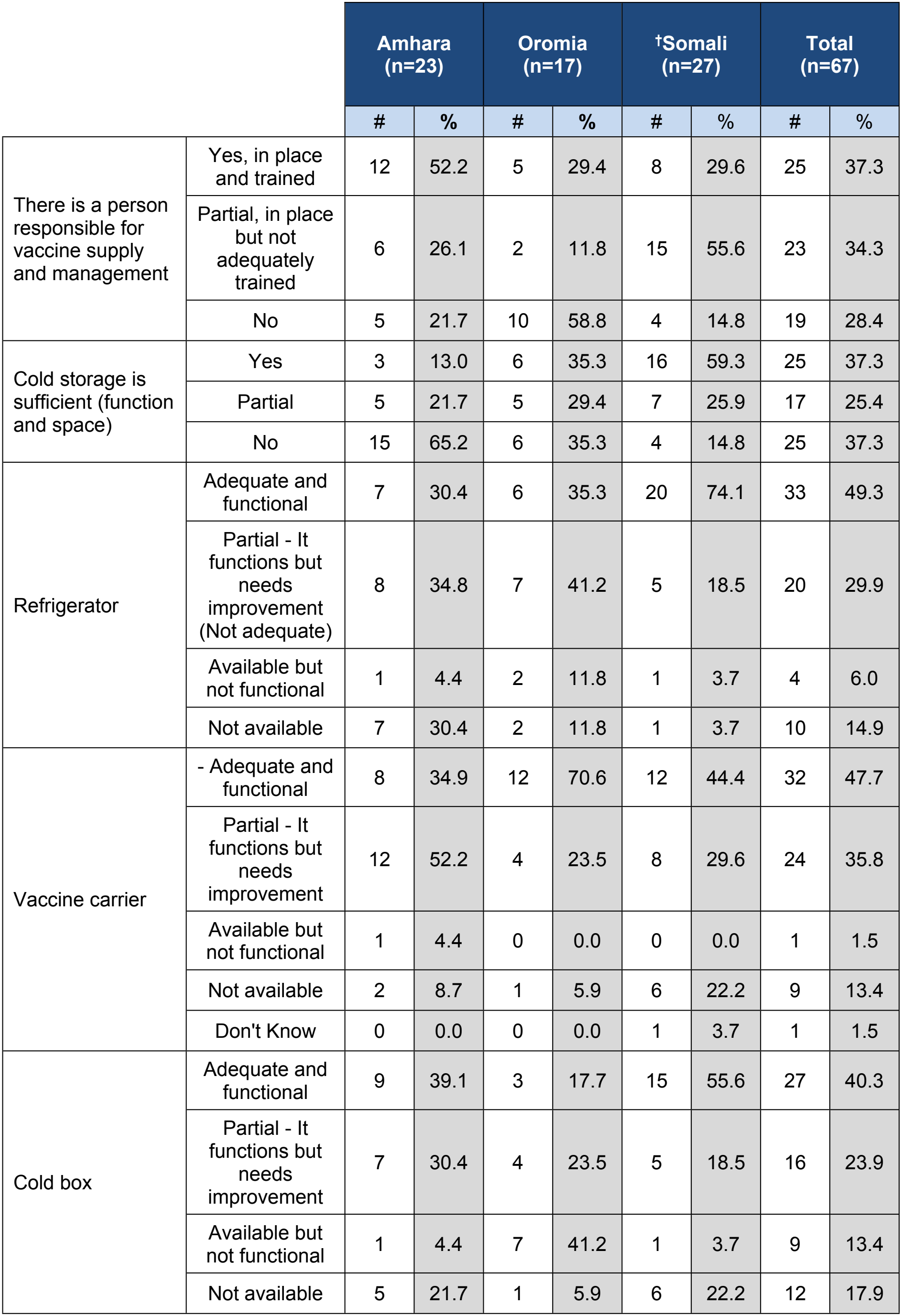
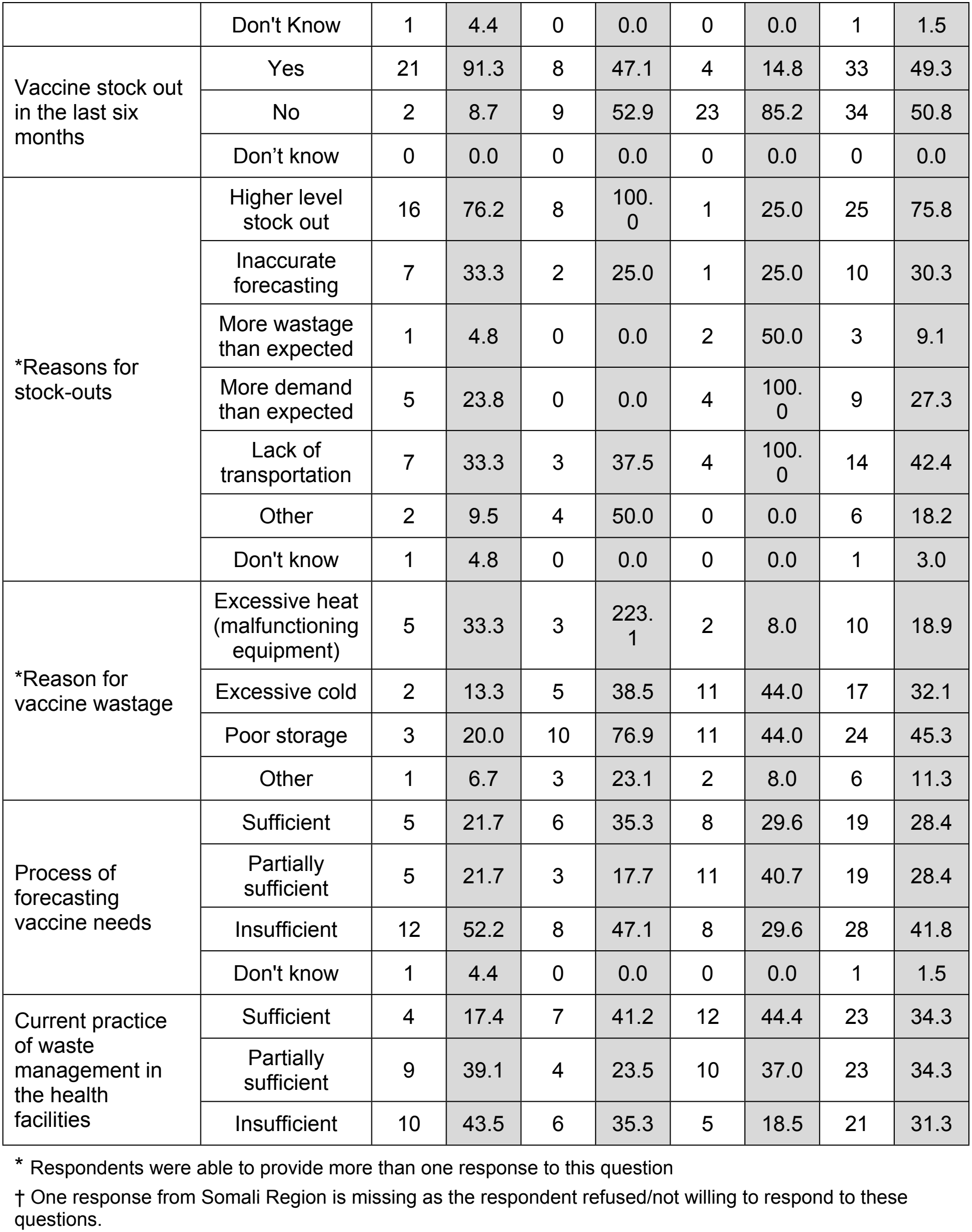
Vaccine supply, quality, and logistics.

Fewer than a third (n=19/67, 28.4%) of facilities deemed their process for forecasting vaccine needs to be sufficient. Half of the facilities (n=33/67, 49.3%) across the three regions reported experiencing at least one stockout in the preceding six months before the survey; in Amhara nearly all facilities (n=21/23, 91.3%) reported having experienced a recent stockout (compared to 47.1% [n=8/17]in Oromia, and only 4.8%[n=4/27] in Somali). The most common reason provided for stockouts in Amhara and Oromia was a stockout higher in the supply chain (Amhara n=16/21, 76.2%; Oromia n=8/8,100%). Other reasons for stockout in these two regions were inaccurate forecasting (Amhara n= 7/21, 33.3%); Oromia (n=2/8, 25%), higher than expected demand (Amhara n=5/21, 23.8%), and lack of transportation (Amhara n= 7/21, 33.3%; Oromia n=3/8, 37.5%). In the Somali Region, the most common reasons for stockouts were more demand than expected (n=4/4, 100%), lack of transportation (n= 4/4, 100%), and wastage (n= 2/4, 50%).

In facilities with a functional, or partially functional refrigerator, poor temperature control (either due to poor storage or malfunctioning equipment) was the most common reason for vaccine wastage; vaccines were typically discarded due to excessive heat (Amhara (n=5/15, 33.3%); Oromia (n=3/13, 23.1%); Somali (n=2/25, 8.0%) (typically relating to equipment malfunction), excessive cold (Amhara n=2/15 [13.3. %], Oromia (n=5/13 [38.5%], Somali n= 11/25, [44.0%]), or poor storage practices (e.g. non-vaccine items stored with vaccines) (Amhara n=3/15 [20.0%], Oromia n= 10/13 [76.9%], Somali n=11/25 [44.0%]).

### 4. Service delivery

Most health facilities (n=46/67, 68.7%) reported holding fixed-site immunisation sessions (as opposed to outreach delivery); however, less than half (n=8/17, 47.1%) of the facilities in Oromia reported offering fixed-site sessions (see **Table 4**). Of the facilities offering fixed-site services, 26.1% (n=12/46) reported offering fixed-site immunisation sessions 5-7 days per week, 19.6% (n=9/46) 2-4 days per week, and 54.4% (n=25/46) one day per week. Nearly two-thirds (n=28/46, 60.9%) of facilities reported not having cancelled fixed-site sessions at any point over the preceding three months; nonetheless, five of the eight (62.5%) facilities offering fixed-site services in Oromia reported having cancelled fixed-site sessions at least once over the same period. Reasons for cancellation across all facilities included: insufficient staffing (n=14/18, 18.8%), insufficient funds (including salaries) (n=6/18, 33.3%), and insufficient equipment/supplies (including vaccines) (n=3/18, 16.7%).

**Table 4.** Service delivery: Modalities (static and outreach) and defaulter tracing mechanisms.

|  |  | **Amhara (n=23)** |  | **Oromia (n=17)** |  | **†Somali (n=27)** |  | **Total (n=67)** |  |
|  |  | **#** | **%** | **#** | **%** | **#** | **%** | **#** | **%** |
|---|---|---|---|---|---|---|---|---|---|
| The facility has fixed site immunisation session | Yes | 18 | 78.3 | 8 | 48.1 | 20 | 74.1 | 46 | 68.7 |
|  | No | 5 | 21.7 | 9 | 52.9 | 7 | 25.9 | 21 | 31.3 |
| Frequency of fixed-site immunisation sessions | 5-7 days per week | 7 | 30.4 | 1 | 5.9 | 4 | 14.8 | 12 | 17.9 |
|  | 2-4 days per week | 3 | 13.0 | 3 | 17.7 | 3 | 11.1 | 9 | 13.4 |
|  | 1 day per week | 8 | 34.8 | 4 | 23.5 | 13 | 48.2 | 25 | 37.3 |
| In the last three months were any fixed-site sessions cancelled? | No fixed sessions were cancelled | 13 | 72.2 | 3 | 37.5 | 9 | 33.3 | 12 | 17.9 |
|  | Partial - lacked staff to conduct session | 3 | 60.0 | 5 | 100 | 6 | 75.0 | 14 | 77.8 |
|  | Partial - lacking funds/salary | 0 | 0.0 | 1 | 20.0 | 5 | 62.5 | 6 | 33.3 |
|  | Partial - lacking vaccines or supplies | 0 | 0.0 | 1 | 20.0 | 2 | 25.0 | 3 | 16,7 |
|  | Partial - other - please note reason | 2 | 40.0 | 0 | 0.0 | 0 | 0.0 | 2 | 11.1 |
|  | Don't know | 0 | 0.0 | 0 | 0.0 | 0 | 0.0 | 0 | 0.0 |
| Frequency of outreach immunisation sessions | HF does not conduct outreach | 12 | 52.2 | 2 | 11.8 | 8 | 29.6 | 22 | 32.8 |
|  | 1 per week | 0 | 0.0 | 0 | 0.0 | 8 | 42.1 | 8 | 11.8 |
|  | 1 per every 2 weeks | 0 | 0.0 | 1 | 6.7 | 7 | 36.8 | 8 | 17.8 |
|  | 1 per every 4 weeks | 6 | 54.6 | 9 | 60.0 | 2 | 10.5 | 17 | 37.8 |
|  | Less than 1 per every 4 weeks | 2 | 18.2 | 5 | 33.3 | 2 | 10.5 | 9 | 20.0 |
|  | Don't know | 3 | 27.3 | 0 | 0.0 | 0 | 0.0 | 3 | 6.7 |
| Obstacles of good outreach session* | No barriers - outreach is high quality | 0 | 0.0 | 2 | 13.3 | 3 | 15.0 | 5 | 11.1 |
|  | Insufficient transport | 10 | 90.9 | 11 | 84.6 | 15 | 88.2 | 36 | 90.0 |
|  | Not enough staff | 8 | 72.7 | 3 | 23.1 | 8 | 47.1 | 19 | 47.5 |
|  | Insufficient reimbursement for staff | 11 | 100 | 4 | 30.8 | 9 | 52.9 | 24 | 60.0 |
|  | Poor planning (i.e. Timing or location) | 8 | 72.7 | 3 | 23.1 | 8 | 47.1 | 19 | 47.5 |
|  | Frequent stock outs | 11 | 100 | 2 | 15.4 | 0 | 0.0 | 13 | 32.5 |
|  | Other | 4 | 36.4 | 2 | 15.4 | 1 | 5.9 | 7 | 17.5 |
|  | Don't Know | 2 | 18.2 | 0 | 0.0 | 0 | 0.0 | 2 | 5.0 |
| *Reasons for outreach session cancellation | No outreach sessions were cancelled | 2 | 18.2 | 4 | 26.7 | 8 | 40.0 | 14 | 31.1 |
|  | Lacking staff to conduct session | 4 | 44.4 | 0 | 0.0 | 4 | 33.3 | 8 | 25.8 |
|  | Lacking transportation | 0 | 0.0 | 7 | 63.6 | 11 | 91.7 | 18 | 58.1 |
|  | Lacking funds/salary | 0 | 0.0 | 0 | 0.0 | 3 | 25.0 | 3 | 9.7 |
|  | Lacking vaccines or supplies | 1 | 11.1 | 0 | 0.0 | 0 | 0.0 | 1 | 3.2 |
|  | Other | 2 | 22.2 | 3 | 27.3 | 0 | 0.0 | 5 | 16.1 |
|  | Don't know | 1 | 11.1 | 1 | 9.1 | 1 | 8.3 | 3 | 9.7 |
| Defaulter tracing of UI children | Sufficient | 8 | 34.8 | 4 | 23.5 | 6 | 22.2 | 18 | 26.9 |
|  | Partially sufficient | 8 | 34.8 | 3 | 17.7 | 17 | 63.0 | 28 | 41.8 |
|  | Insufficient | 4 | 17.4 | 10 | 58.8 | 2 | 7.41 | 16 | 23.9 |
|  | Does not trace | 1 | 4.4 | 0 | 0.0 | 0 | 0.0 | 1 | 1.5 |
|  | Don't know | 2 | 8.7 | 0 | 0.0 | 2 | 7.4 | 4 | 6.0 |
| Reaching ZD children | Sufficient | 3 | 13.0 | 3 | 17.7 | 6 | 22.2 | 12 | 17.9 |
|  | Partially sufficient | 13 | 56.5 | 1 | 5.9 | 16 | 59.3 | 30 | 44.8 |
|  | Insufficient | 5 | 21.7 | 13 | 76.5 | 5 | 18.5 | 23 | 34.3 |
|  | Not applicable | 2 | 8.7 | 0 | 0.0 | 0 | 0.0 | 2 | 3.0 |
|  | Don't know | 0 | 0.0 | 0 | 0.0 | 0 | 0.0 | 0 | 0.0 |
| *Mechanisms used to track defaulters | Health extension worker | 18 | 78.3 | 16 | 94.1 | 24 | 78.6 | 88.9 | 86.6 |
|  | Women development army | 16 | 69.6 | 12 | 70.6 | 5 | 18.5 | 33 | 49.2 |
|  | Community mobilisation campaigns | 7 | 30.4 | 6 | 35.3 | 8 | 29.6 | 21 | 31.3 |
|  | Active defaulter tracers (Phone calls) | 9 | 39.1 | 5 | 29.4 | 9 | 33.3 | 23 | 34.3 |
|  | Community volunteers | 5 | 21.7 | 7 | 41.2 | 0 | 0.0 | 12 | 17.9 |
|  | Other | 3 | 13.0 | 2 | 11.8 | 2 | 7.1 | 5 | 7.5 |
| Number of children required to open a measles vaccines vial | One child | 0 | 0.0 | 0 | 0.0 | 2 | 7.7 | 2 | 3.0 |
|  | 2-3 children | 0 | 0.0 | 0 | 0.0 | 4 | 15.4 | 4 | 6.1 |
|  | 4-10 children | 22 | 95.7 | 17 | 100.0 | 20 | 76.9 | 59 | 89.4 |
|  | Don't know | 1 | 4.4 | 0 | 0.0 | 0 | 0.0 | 1 | 1.5 |
| Immunisation is integrated to routine services | Yes | 17 | 73.9 | 16 | 94.1 | 10 | 37.0 | 43 | 64.2 |
|  | No | 5 | 21.7 | 1 | 5.9 | 16 | 59.3 | 22 | 32.8 |
|  | Don't know | 1 | 4.4 | 0 | 0.0 | 1 | 3.7 | 2 | 3.0 |

\* Respondents were able to provide more than one response to this question
† One response from Somali Region is missing as the respondent refused/not willing to respond to these questions

Two-thirds of facilities (n=45/67, 67.2%) reported conducting outreach immunisation sessions; this was the most common delivery modality in Oromia (n=15/17, 88.4%) and Somali (n=19/27, 70.1%). Weekly outreach sessions were reported only in the Somali region; in Amhara and Oromia, they were typically offered monthly. Only 11.1% (n=5/45) of facilities reported experiencing no challenges when holding outreach sessions. The most frequently stated challenges with holding outreach sessions included: insufficient transport (n=36/40, 90.0%), insufficient staff (n=25/40, 62.5%), insufficient funds to reimburse staff (n=24/40, 60.0%), poor planning (n=19/40, 47.5%), and stock-outs (n=13/40, 32.5%). Nearly all health facilities (n=59/66, 89.4%) reported that they would open a vial of measles vaccine only if between 4 and 10 children were present.

Defaulter tracing of UI children was described as: ‘sufficient’ by just over a quarter (n=18/67, 26.9%) of facilities, ‘partly sufficient’ by 41.8% (n=28/67) of facilities, and ‘insufficient’ by 23.9% of facilities (n=16/67). Only one (1.5%) facility reported not carrying out defaulter tracing. Only 12 (17.9%) of the 67 facilities reported carrying out activities specifically aimed at reaching ZD children; close to half of facilities (n=30/67, 44.8%) indicated that these activities were ‘partly sufficient’, and a third indicated that they were ‘insufficient’ (n= 23/67, 34.3%). The most common defaulter tracing mechanisms reported were: follow-up by health extension workers (n=58/67, 86.6%), follow-up by members of the Women’s Development Army (n=33/67, 49.3%), community mobilisation campaigns (n=21/67,31.3%), active defaulter tracing (i.e. phone calls) (n=23/67, 34.3%), and follow-up by community volunteers (n=12/67, 17.9%).

Over two-thirds of facilities (n=43/67, 64.2%) integrated immunisation sessions into other services (e.g. other child and maternal health services).

#### Caregiver access, uptake and perceptions of service delivery quality

Caregivers who attended the health facility on days when immunisation services were offered were offered a brief exit interview. Caregivers who consented to an interview were asked all questions on the data collection form but were not required to answer any if certain questions made them uncomfortable or if they simply did not wish to respond. Of those interviewed nearly all expressed satisfaction with the vaccination services they had received (n=207/221, 93.7%); satisfaction was highest in Amhara (n=92/96, 95.8%), and lowest in Oromia (n=17/21, 81%) (see **Table 5**). Nearly all respondents (n=202/219, 92.2%) believed that vaccines protected their child from disease, and only (n=16/218, 7.3%) had refused vaccination in the past. Nearly all respondents indicated that they would vaccinate future children (n=209/220, 95.0%). Most respondents (n=180/222, 81.1%) were able to present a vaccination card for their child on the day of their visit. Most caregivers had heard about vaccination from health workers (n=161/222, 72.5%), community groups (n=90/222, 40.5%), the media (e.g., radio, television, posters) (n=29/222, 13.1%), and friends (n=21/222, 9.5%).

**Table 5.**
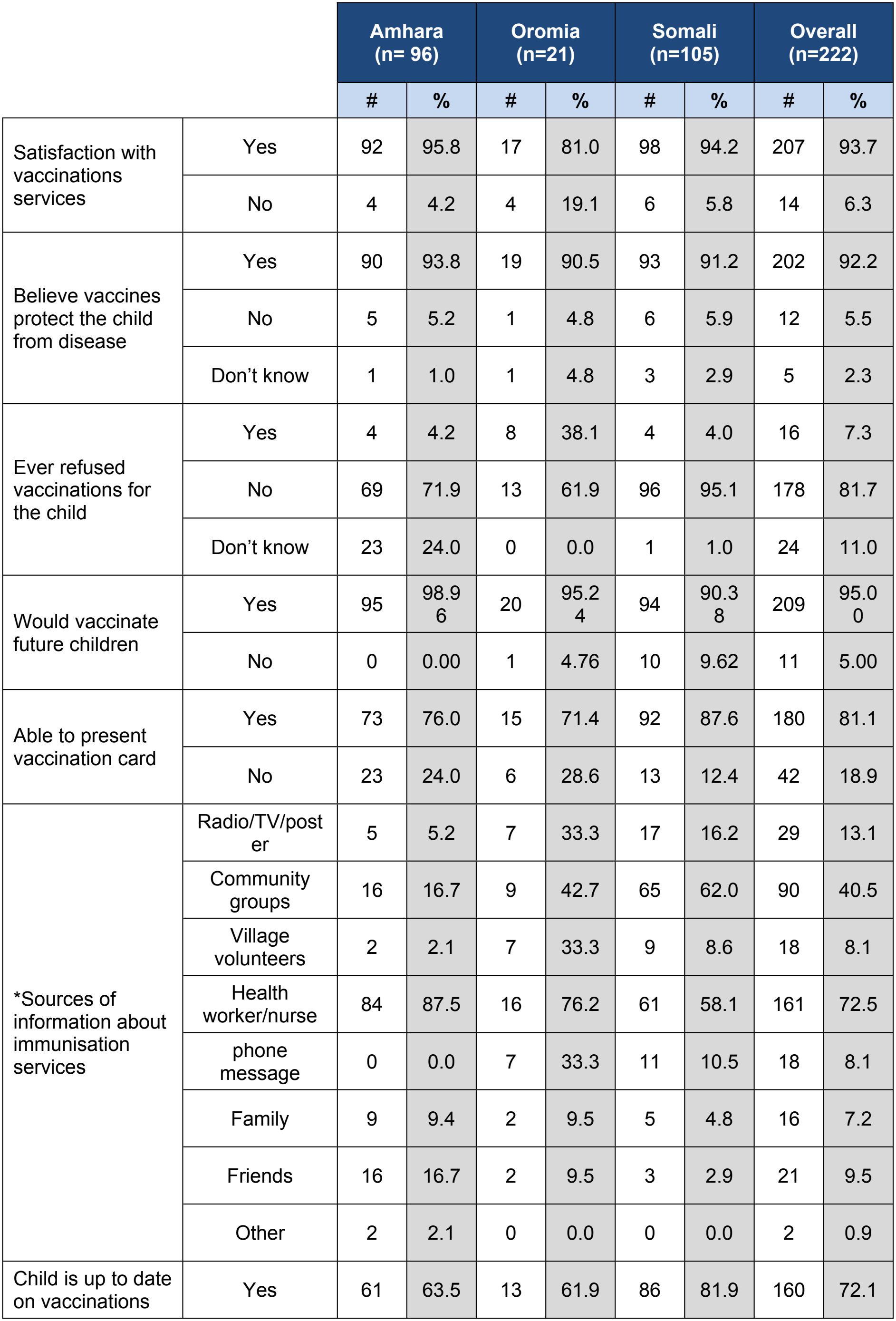
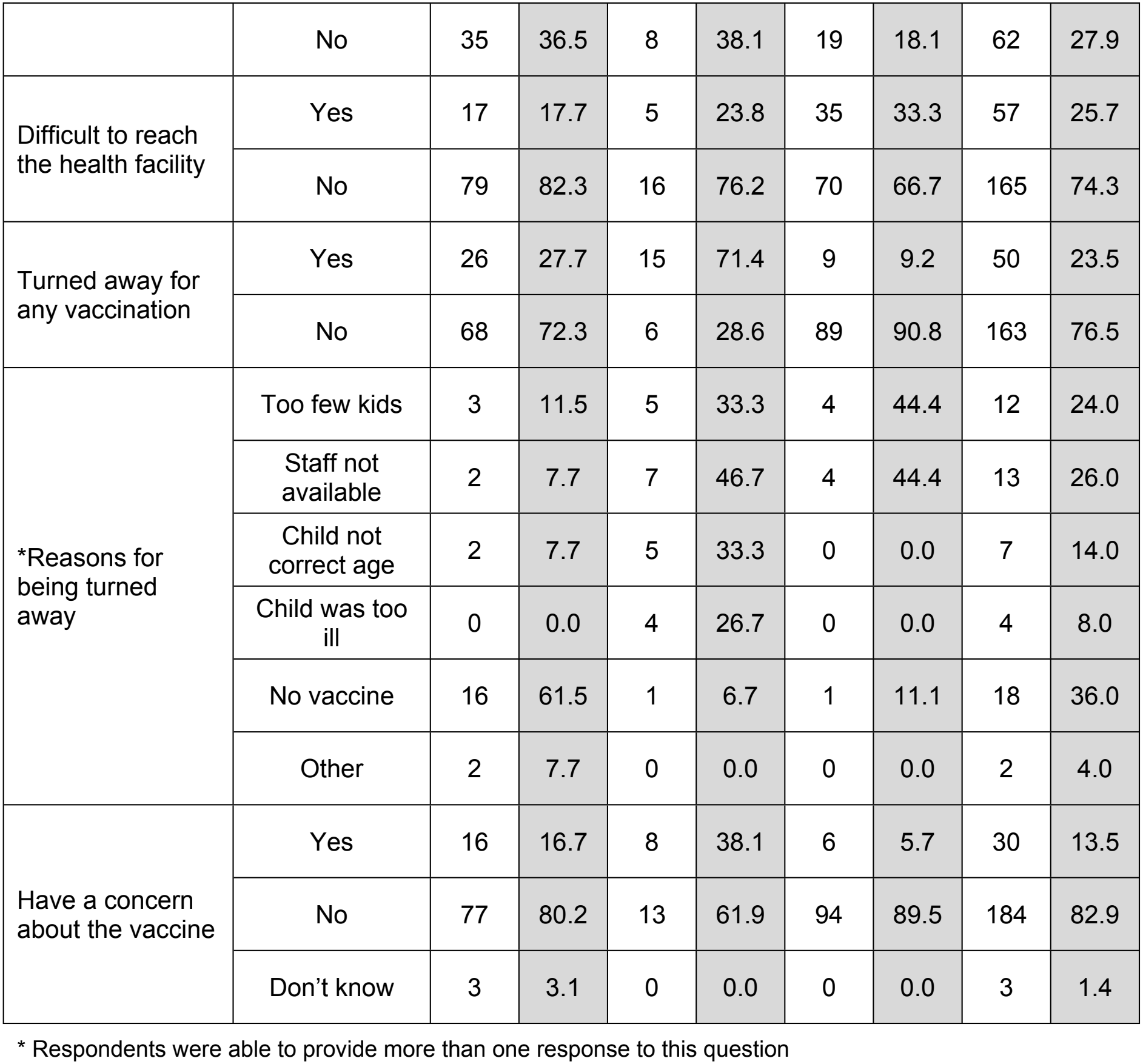
Service delivery: Caregivers’ views, satisfaction, and beliefs towards vaccination service provision.

Only 72.1% (n=160/222) of caregivers indicated that their child was up to date on his/her vaccinations. In Oromia, only (n=13/21, 61.9%) of children were up to date. The most common reasons for not being up to date on vaccination were: lack of awareness/clarity on vaccination schedule (n=22/62, 35.5%), forgot to take the child for vaccination (n=19/62,30.7%), lack of transport (n=4/62, 6.5%), and ‘other’ (e.g. caregivers were waiting for the child to be baptised before vaccination) (n=14/62, 22.6%). A quarter of caregivers (n=57/222, 25.7%) reported that it was difficult to reach the health facility; this was particularly problematic in the Somali region (n=35/105, 33.3%). One quarter of caregivers (n=50/213, 23.5%) had, at some point, attended the facility to obtain vaccination services for their child and had been turned away or told to return at a later date/time. The most commonly cited reasons for being turned away were: no vaccine (n=18/50, 36.0%), no staff (n=13/50, 26.0%), too few children to justify delivering services (n=12/50, 24.0%), child not the correct age (n=7/50, 14.0%), and the child was too ill to vaccinate (n=4/50, 8.0%). Overall, relatively few caregivers had concerns about the vaccine (n=30/222, 13.5%); though 38.1% (n=8/21) of caregivers in Oromia expressed concerns. The most common concern, by far, was fear of side effects (n=22/30,73.3%).

#### Observed health service delivery barriers and facilitators

Members of the research team observed vaccination services at 50 facilities across the three regions. A total of 217 individual vaccination sessions were observed (see **Table 6**); in all cases, at least one child aged 0 to 23 months was vaccinated. Though at nearly all facilities the staff appeared polite and organised (n=46/49, 93.9%), at 20.0% (n=10/50) of facilities the staff did not appear to have the skills required to manage a vaccination session. There were not enough staff present to adequately manage vaccination in 44% (n=22/50) of facilities [data not shown]. In 78.2% (n= 169/216) of vaccination sessions caregivers were told when the child was due for follow-up vaccines. Only 56.1% of caregivers were informed about potential side-effects (n=120/214); in Oromia only 40.0% (n= 6/15) of caregivers were informed about side-effects. When caregivers asked questions about vaccination an answer was provided only half (n= 72/143, 50.4%) of the time; in Amhara caregiver questions were only answered in one (1.5%) out of the 66 sessions during which a question was asked. Caregivers were told which vaccines the child was receiving in 61.4% (n=132/215) of the observed sessions. Children were administered the appropriate vaccine for age in 89.3% (n=192/215) of sessions; this proportion was lowest in Oromia, at 80.0%).

**Table 6.** Service delivery: Vaccination session observation in the visited health facilities.

|  |  | **Amhara<br>(n=97)** |  | **Oromia<br>(n=15)** |  | **Somali<br>(n=105)** |  | **Overall<br>(n=217)** |  |
|  |  | # | % | # | % | # | % | # | % |
|---|---|---|---|---|---|---|---|---|---|
| Caregivers were told when the child was due for any follow-up | Yes | 81 | 83.5 | 13 | 86.7 | 75 | 72.1 | 169 | 78.2 |
|  | No | 16 | 16.6 | 2 | 13.3 | 29 | 27.9 | 47 | 21.8 |
| Caregivers were informed about side-effects | Yes | 46 | 47.9 | 6 | 40.0 | 68 | 66.0 | 120 | 56.1 |
|  | No | 50 | 52.1 | 9 | 60.0 | 35 | 34.0 | 94 | 43.9 |
| When caregiver asks any questions answer is given | Yes | 1 | 1.5 | 10 | 100. | 61 | 91.0 | 72 | 50.4 |
|  | No | 65 | 98.5 | 0 | 0.0 | 6 | 9.0 | 71 | 49.7 |
| Caregivers were told which vaccines the child was receiving | Yes | 29 | 30.5 | 13 | 86.7 | 90 | 85.7 | 132 | 61.4 |
|  | No | 66 | 69.5 | 2 | 13.3 | 15 | 14.3 | 83 | 38.6 |
| Children were administered the appropriate vaccine | Yes | 81 | 84.4 | 12 | 80.0 | 99 | 95.2 | 192 | 89.3 |
|  | No | 15 | 15.6 | 3 | 20.0 | 5 | 4.8 | 23 | 10.7 |

### 5. Immunisation coverage

In 26.9% (n=18/67) of facilities a staff member was in place, and adequately trained, to manage (and use) data in the facility; in Oromia less than half (n=8/17, 47.1%) of facilities had a staff member in post to manage data (though five of these staff members were deemed to be in need to data management training) (see **Table 7**). Of the 67 facilities surveyed, 32 (47.8%) reported not having experienced any stock-outs of government-issued data recording/data reporting tools. Tally sheets (n=26/67, 38.8%), monitoring charts (n=22/67, 32.8%), and vaccine stock books (n=18/67, 26.9%) were the most frequently reported stock-outs. Only 21.7% (n=5/23) of facilities in Amhara reported not having any stock-outs of data recording/data reporting tools.

**Table 7.**
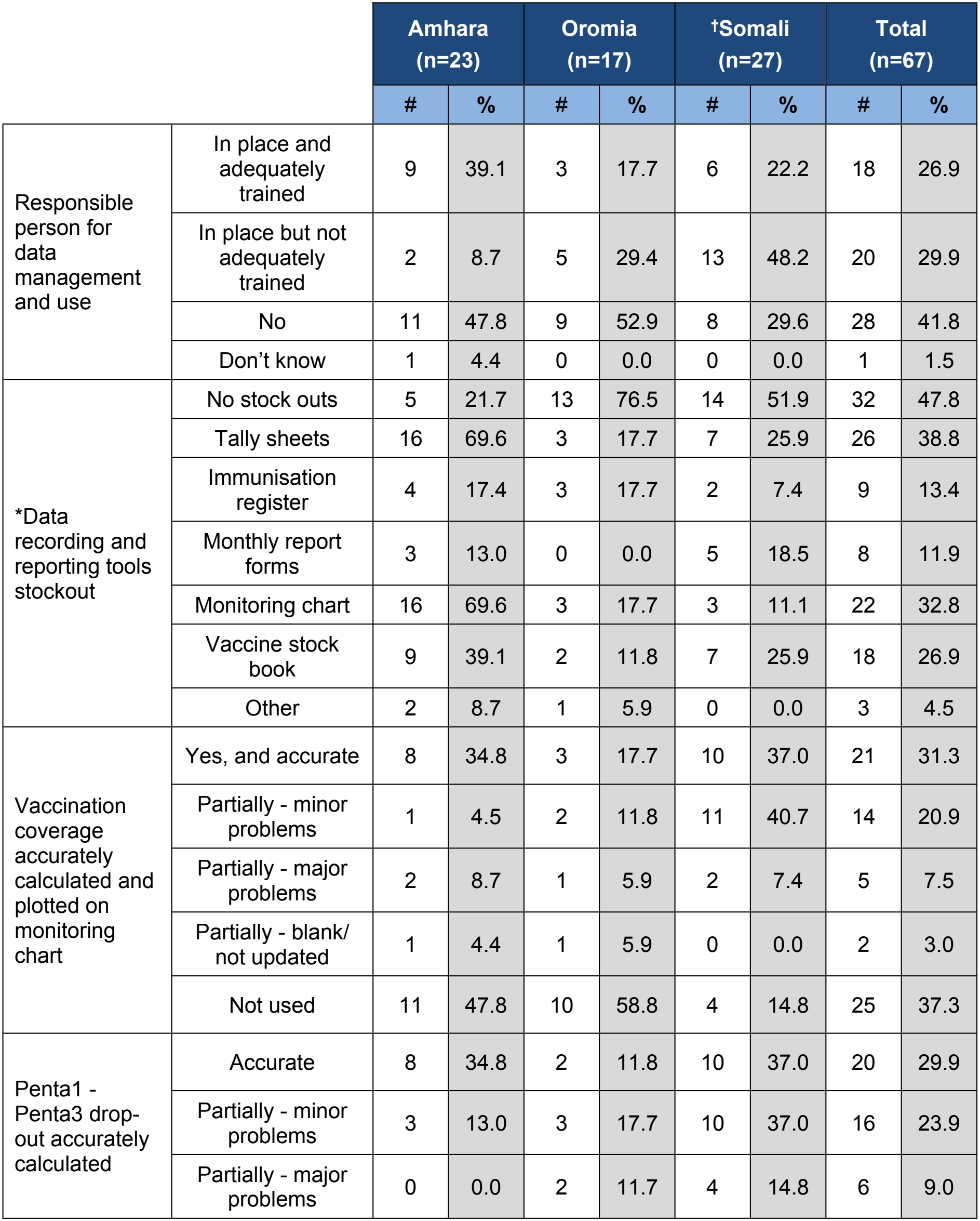
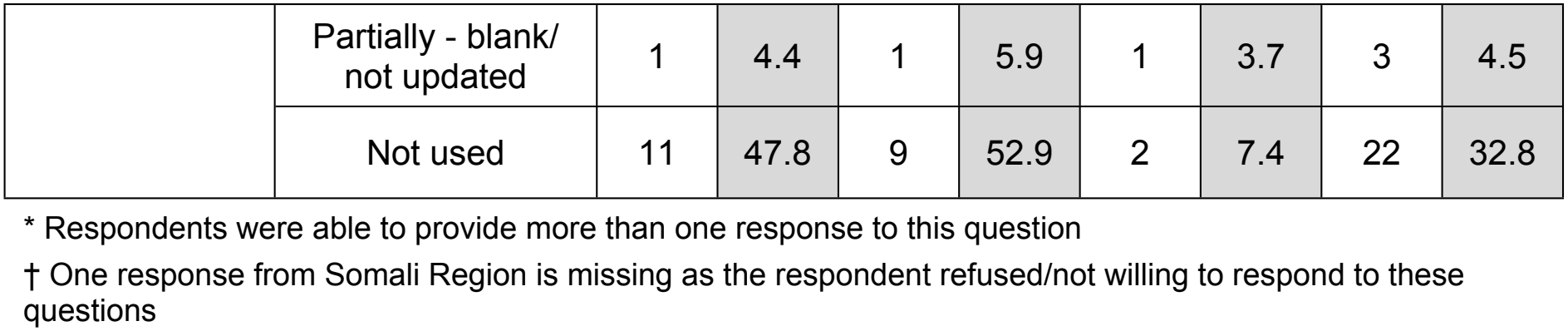
Immunisation coverage.

Less than a third (n=21/67, 31.3%) of facilities accurately calculated and plotted vaccination coverage on the facility monitoring chart; only 17.7% (n=3/17) of facilities in Oromia did so. Penta 1/Penta 3 drop-out calculations showed a similar pattern, with less than a third (n=20/67, 29.9%) of all facilities – and 11.8% (n=2/17) in Oromia – accurately calculating Penta drop-out. Vaccination coverage monitoring was not carried out at all in 37.3% (n= 25/67) of facilities.

### 6. Disease surveillance

Acute flaccid paralysis (AFP) and measles are reportable priority diseases in Ethiopia. As such, facility respondents were asked to provide a case definition of AFP, and measles. Overall, 60.6% (n=40/66) of respondents were able to provide a correct case definition of AFP, and 76.1% (n=51/67) of measles (see **Table 8**). Less than half (n=29/67, 43.3%) of the facilities had all the forms and supplies needed to investigate and report a case of suspected AFP or of measles. Only 13.4% (n=9/67) of facilities had a staff member in place, and adequately trained, who was responsible for surveillance activities.

**Table 8.**
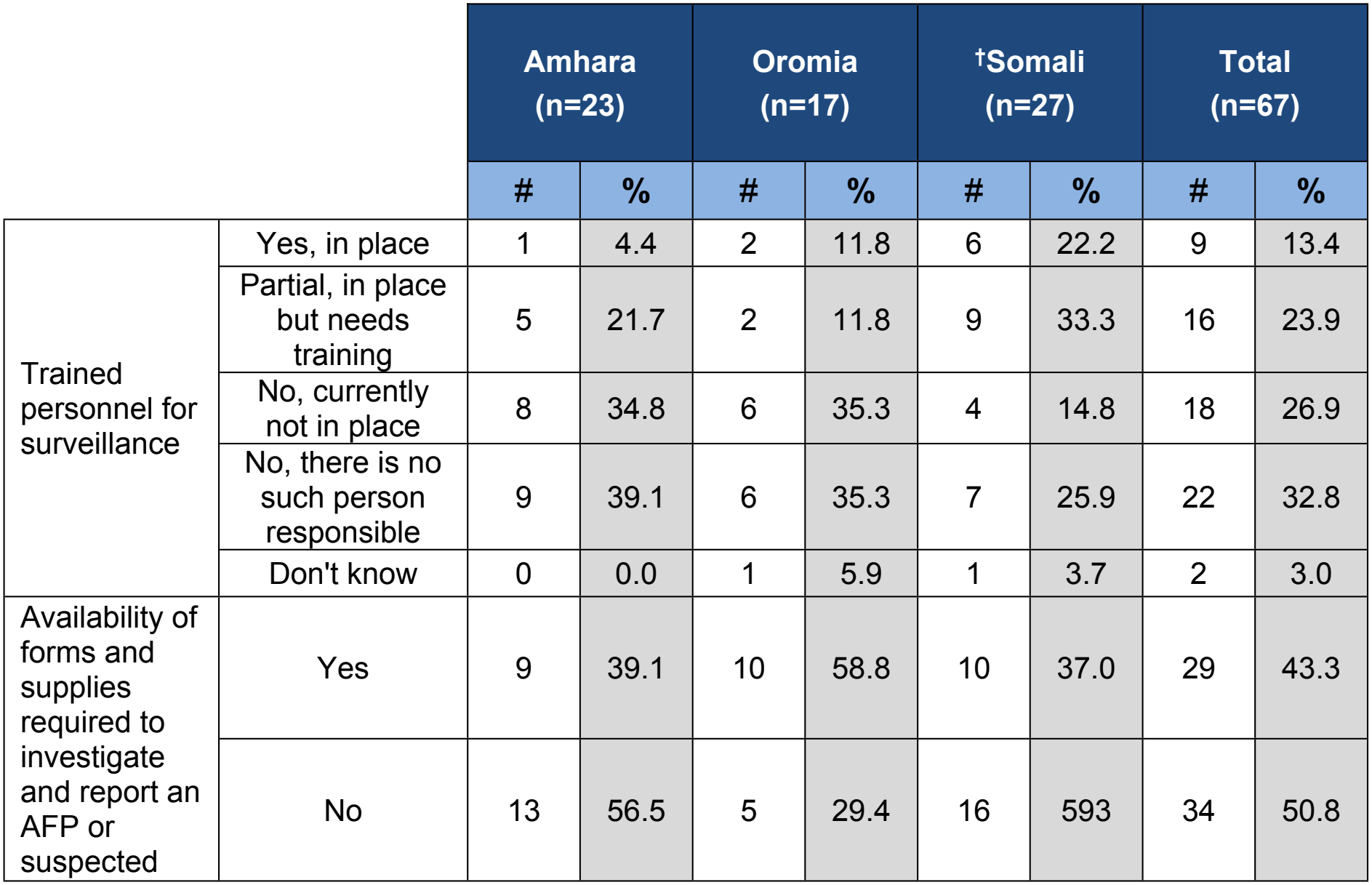
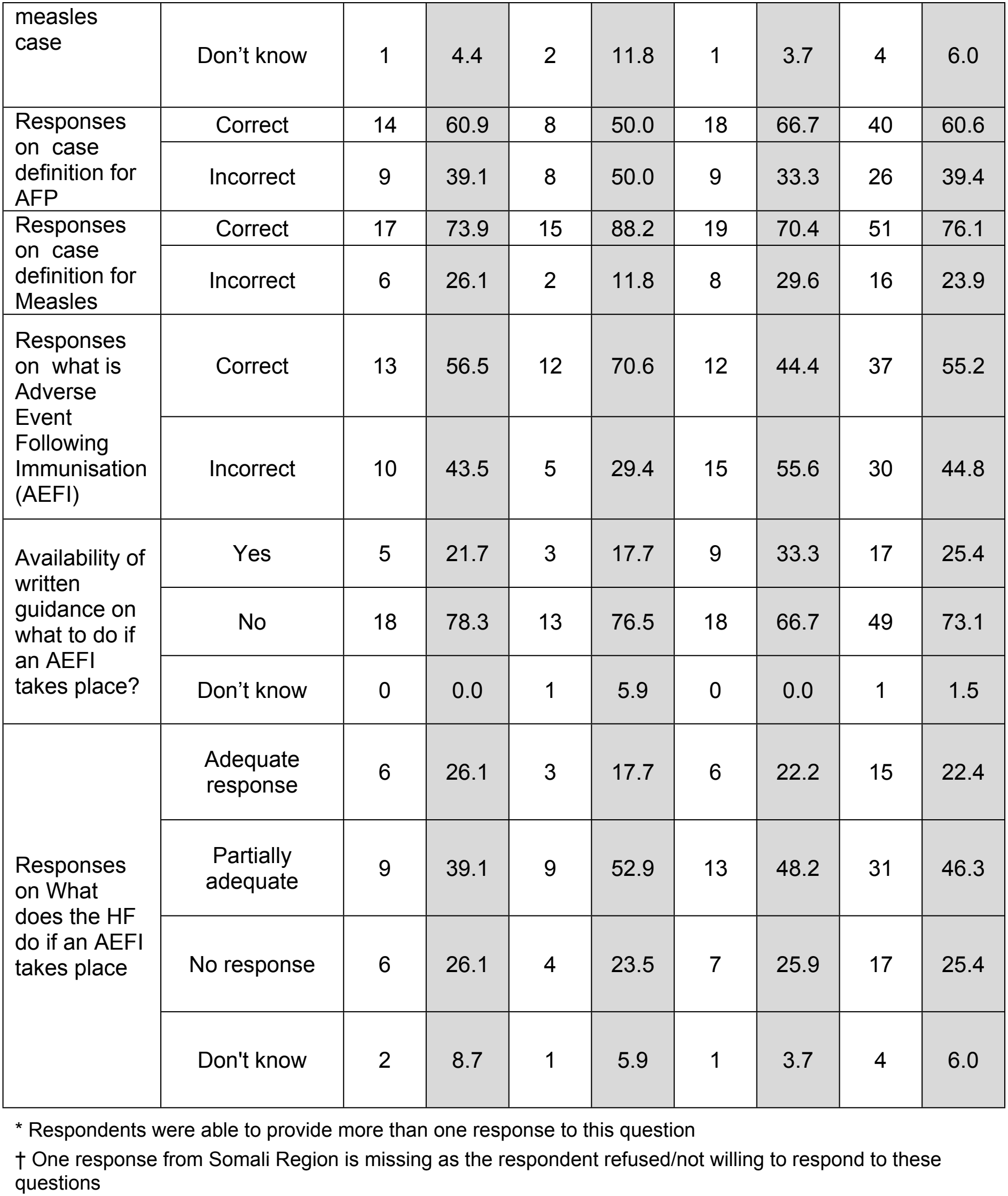
Disease surveillance.

|  |  | **Amhara<br>(n=23)** |  | **Oromia<br>(n=17)** |  | **<sup>†</sup>Somali<br>(n=27)** |  | **Total<br>(n=67)** |  |
|  |  | **#** | **%** | **#** | **%** | **#** | **%** | **#** | **%** |
|---|---|---|---|---|---|---|---|---|---|
| Trained personnel for surveillance | Yes, in place | 1 | 4.4 | 2 | 11.8 | 6 | 22.2 | 9 | 13.4 |
|  | Partial, in place but needs training | 5 | 21.7 | 2 | 11.8 | 9 | 33.3 | 16 | 23.9 |
|  | No, currently not in place | 8 | 34.8 | 6 | 35.3 | 4 | 14.8 | 18 | 26.9 |
|  | No, there is no such person responsible | 9 | 39.1 | 6 | 35.3 | 7 | 25.9 | 22 | 32.8 |
|  | Don't know | 0 | 0.0 | 1 | 5.9 | 1 | 3.7 | 2 | 3.0 |
| Availability of forms and supplies required to investigate and report an AFP or suspected measles case | Yes | 9 | 39.1 | 10 | 58.8 | 10 | 37.0 | 29 | 43.3 |
|  | No | 13 | 56.5 | 5 | 29.4 | 16 | 593 | 34 | 50.8 |
|  | Don’t know | 1 | 4.4 | 2 | 11.8 | 1 | 3.7 | 4 | 6.0 |
| Responses on case definition for AFP | Correct | 14 | 60.9 | 8 | 50.0 | 18 | 66.7 | 40 | 60.6 |
|  | Incorrect | 9 | 39.1 | 8 | 50.0 | 9 | 33.3 | 26 | 39.4 |
| Responses on case definition for Measles | Correct | 17 | 73.9 | 15 | 88.2 | 19 | 70.4 | 51 | 76.1 |
|  | Incorrect | 6 | 26.1 | 2 | 11.8 | 8 | 29.6 | 16 | 23.9 |
| Responses on what is Adverse Event Following Immunisation (AEFI) | Correct | 13 | 56.5 | 12 | 70.6 | 12 | 44.4 | 37 | 55.2 |
|  | Incorrect | 10 | 43.5 | 5 | 29.4 | 15 | 55.6 | 30 | 44.8 |
| Availability of written guidance on what to do if an AEFI takes place? | Yes | 5 | 21.7 | 3 | 17.7 | 9 | 33.3 | 17 | 25.4 |
|  | No | 18 | 78.3 | 13 | 76.5 | 18 | 66.7 | 49 | 73.1 |
|  | Don’t know | 0 | 0.0 | 1 | 5.9 | 0 | 0.0 | 1 | 1.5 |
| Responses on What does the HF do if an AEFI takes place | Adequate response | 6 | 26.1 | 3 | 17.7 | 6 | 22.2 | 15 | 22.4 |
|  | Partially adequate | 9 | 39.1 | 9 | 52.9 | 13 | 48.2 | 31 | 46.3 |
|  | No response | 6 | 26.1 | 4 | 23.5 | 7 | 25.9 | 17 | 25.4 |
|  | Don't know | 2 | 8.7 | 1 | 5.9 | 1 | 3.7 | 4 | 6.0 |

\* Respondents were able to provide more than one response to this question
† One response from Somali Region is missing as the respondent refused/not willing to respond to these questions

Respondents were also asked to provide a definition of Adverse Event Following Immunization (AEFI). Just over half (n=37/67, 55.2%) of respondents were able to provide a correct definition of AEFI; and only 22.4% (n=15/67) of respondents were able to provide an adequate description of proper AEFI management. Only 25.4% (n=17/67) of facilities had written guidance on the management of AEFIs.

### 7. Demand Generation

Only 17.9% (n=12/67) of facilities had a staff member in place, and adequately trained, who was responsible for communication and social mobilisation (see **Table 9**). Only 15.2% (n=10/66) of facilities reported significant instances of individual or community resistance to childhood vaccination in the facility catchment area; however, over a quarter of facilities 26.1% (n=6/23) in Amhara reported resistance to vaccination.

**Table 9.** Demand generation.

|  |  | **Amhara<br>(n=23)** |  | **Oromia<br>(n=17)** |  | **Somali<br>(n=27)** |  | **Total<br>(n=67)** |  |
|  |  | **#** | **%** | **#** | **%** | **#** | **%** | **#** | **%** |
|---|---|---|---|---|---|---|---|---|---|
| Communication and social mobilisation person is available | Yes, in place and trained | 4 | 17.4 | 2 | 11.8 | 6 | 22.2 | 12 | 17.9 |
|  | Partial - in place but needs training | 5 | 21.7 | 2 | 11.8 | 11 | 40.7 | 18 | 26.9 |
|  | No, currently not in place | 9 | 39.1 | 7 | 41.2 | 3 | 11.1 | 19 | 28.4 |
|  | No, there is no such person | 4 | 17.4 | 6 | 35.3 | 7 | 25.9 | 17 | 25.4 |
|  | Don’t know | 1 | 4.4 | 0 | 0.0 | 0 | 0.0 | 1 | 1.5 |
| Presence of individual or community-level resistance to vaccination | Yes | 6 | 26.1 | 2 | 12.5 | 2 | 7.4 | 10 | 15.2 |
|  | No | 17 | 73.9 | 14 | 87.5 | 25 | 92.6 | 56 | 84.9 |
| *Channels for communication & social mobilisation activities conducted by the HF | Community health workers | 22 | 95.7 | 16 | 94.1 | 21 | 77.9 | 59 | 88.1 |
|  | Community groups | 17 | 73.9 | 13 | 76.5 | 10 | 37.0 | 40 | 59.7 |
|  | Using public announcements | 7 | 30.4 | 3 | 17.7 | 6 | 22.2 | 16 | 23.9 |
|  | Door to door visits | 11 | 47.8 | 4 | 23.5 | 19 | 70.4 | 34 | 50.8 |
|  | Religious leaders | 10 | 43.5 | 9 | 52.9 | 1 | 3.7 | 20 | 29.9 |
|  | Social media/ internet / email | 2 | 8.7 | 0 | 0.0 | 2 | 7.4 | 4 | 6.0 |
|  | Phone-based messages | 9 | 39.1 | 0 | 0.0 | 2 | 7.4 | 11 | 16.4 |
| There is a coordination between HF local authorities, community leaders and local partners* | Yes - to a good degree | 9 | 39.1 | 7 | 41.2 | 13 | 48.2 | 29 | 43.3 |
|  | Partially | 8 | 34.8 | 9 | 52.9 | 10 | 37.0 | 27 | 40.3 |
|  | No | 6 | 26.1 | 1 | 5.9 | 4 | 14.8 | 11 | 16.4 |

\* Respondents were able to provide more than one response to this question
† One response from Somali Region is missing as the respondent refused/not willing to respond to these questions

The most common communication and social mobilisation activities carried out by health facilities were: information provided by community health workers (n=59/67, 88.1%), information sharing by community groups (n=40/67, 59.7%), door-to-door communication and social mobilisation activities (n=34/67, 50.8%), communication and social mobilisation by religious leaders (n=20/67, 29.9%) (though only one facility in the Somali region reported this activity), and public announcements (n=16/67, 23.9%). Less than half (n=29/67, 43.3%) of facilities reported good coordination with local authorities, community leaders, and local partners.

## DISCUSSION

We conducted a cross sectional survey of the organisation and quality of routine immunisation services in eight districts across the Amhara, Oromia and Somali Regions of Ethiopia. We found several reported positive features in how services were designed and implemented; however, these coexisted with reported operational challenges due to underlying systemic constraints. We also observed regional differences in both the reported strengths and challenges of routine immunisation services.

Across regions, we found a high level of reported integration of routine immunisation with child growth monitoring and other nutrition services, the use of regular outreach sessions and defaulter tracing as vaccination strategies, and high caregiver satisfaction with services received. A 2022 study, based on interviews with vaccination workers in four regions of Ethiopia, including Amhara and Oromia, reported that although there are claims of integrated growth monitoring with immunisation, health workers acknowledged that it is severely compromised by staff and funding shortages (23). Regarding caregiver satisfaction, in contrast to our findings, two systematic reviews and meta-analyses of maternal and parental satisfaction with vaccination services in Ethiopia identified lower levels of satisfaction, at 73% and 65.6%, respectively (24, 25). This contrast may be due to pooled national-level estimates obscuring important sub-national heterogeneity. In Amhara, a unique strength we identified is the support that local community groups provide for immunisation services. This finding is consistent with documented examples of collaboration between immunisation services and grassroots community actors that enabled vaccines to reach remote populations in Amhara (26, 27).

We also identified multiple gaps in immunisation service performance. The problems were primarily implementation rather than design challenges, driven by systemic under-resourcing of routine immunisation services. Despite regional differences in operational challenges, we identified that the main underlying driver is insufficient and inadequately trained vaccination staff, and, to a lesser extent, supply disruptions of vaccines and recording and reporting tools; insufficient technical and logistical supportive services, such as cold chain engineering; funding shortages; and inadequate coordination with stakeholders and communities. These underlying systemic drivers seem to have a synergistic effect that manifests in: the choice of vaccination strategies by facilities (such as half of the facilities in Oromia reportedly not offering fixed-site services and relying more on outreach), the lack of specific activities to reach ZD children in more than four-fifths of surveyed facilities, the cancellation of scheduled vaccination sessions, the cancellation of critical activities in around a third of facilities surveyed, and unavailable services being the commonest reason as to why health workers turned away caregivers seeking vaccination. A 2022 qualitative study in nine regions, including Oromia and Somali Regions, and a 2024 mixed methods study in three regions, including Amhara and Oromia, reveal a similar combination of underlying and surface-level challenges to reaching ZD children, such as poor information and counselling from health workers, irregular and limited service availability, long waiting times, low staff motivation and high turnover, vaccine supply interruptions, power outages and cold-chain failures and inaccessible or non-functional facilities (14, 28).

Our findings indicate that human resources for routine immunisation services face multiple constraints. The first challenge is an insufficient number of staff to carry out essential immunisation activities, reflected in the cancellation of sessions and understaffed vaccination sessions. Ethiopia’s Comprehensive Multi-Year Plan (cMYP) for Immunization (2021–2025) acknowledges that high staff turnover and attrition, low motivation and the rapid expansion of the scope of the immunisation program and type of antigens explain the immunisation program’s understaffing (with sub-national disparities) (29). An evaluation of the Ethiopian National Immunization Programme in 2024 corroborates these findings (30). In addition, we found that fewer than one in four surveyed facilities had dedicated personnel for key functions such as data management, communication and social mobilisation, or vaccine preventable diseases (VPD) surveillance. Some publications similarly report a shortage of staff trained on particular EPI functions, such as data management (29, 31), whilst another reports better availability for VPD surveillance (32).

Our findings also suggest that vaccination staff could be better supported through targeted training and supervision, and that there is a high demand for capacity strengthening. In Amhara, many staff reported limited access to training recently, and caregivers’ questions during vaccination sessions were often left unanswered, indicating a need for better communication skills. In Oromia, there were signs of uncertainty about practices such as ensuring that children receive appropriate vaccines for age and responding to caregivers’ concerns about vaccines. Across regions, supervision in the past six months was insufficient, suggesting fewer opportunities for mentorship, feedback, and skills reinforcement. Our findings are similar to other reports of insufficient supervision, mentoring or on-the-job training in immunisation services (29, 30, 33, 34). For example, Ethiopia’s 2021-2025 cMYP reports irregular supportive supervision and mentorship, poor feedback practices due to staff shortages, and a lack of funding and transport. Given the high staff turnover, the shortcomings in supervision can have a compounded effect on frontline immunization service delivery. Finally, the limited availability, use, and perceived utility of immunisation field guides and microplans, along with knowledge gaps in correct vaccination monitoring and vial-opening policies, suggest the need for further capacity building for vaccination staff. Other studies support these findings: a 2022 cross-sectional study in Tigray region found that knowledge of vaccine handlers on cold chain and vaccine management was poor (35), whilst a 2024 qualitative study reported that microplans are often produced for compliance rather than used in practice, with health workers indicating microplanning burdens, lack of training, and weak translation into action (14).

The Ministry of Health committed to a package of interventions to strengthen immunisation workforce capacity through targeted training, curriculum revision, and mentorship by 2025. This includes, for example, training based on needs assessments, linked to promotion and licensure, and integrated into pre-service education curricula, and rolling out and evaluating a mentorship scheme by 2025 (29). Whilst these measures seem to address some of the challenges we identified in our study, research is needed into their effectiveness and impact on the size and performance of the immunisation workforce. In parallel, other interventions should be rolled out and evaluated to complement these measures. For example, promising interventions include a technical support, training, and supportive supervision package (36), consistent facility-level supportive supervision visits (37), and the use of local medical universities to deliver a capacity-building and supportive supervision package (34).

We also identified other systemic challenges which, whilst less prominent than human resource constraints, still significantly affected immunisation services. Firstly, interruptions to vaccine supply in Amhara and Oromia, as well as disruptions to vaccination and surveillance recording and reporting tools across all regions, contributed to service interruptions and gaps in critical immunisation activities. Secondly, we found that technical and logistical support was often insufficient, as evidenced by vaccine wastage linked to non-functioning or absent non-portable cold chain equipment, and by cancelled vaccination sessions (including outreach). A 2024 qualitative study to assess vaccine supply chain and logistics since reforms in the mid-2010s reports that whilst there have been improvements, vaccine wastages owing to poor forecasts, negligence, and cold chain problems remain common, especially in terms of reach to remote areas (38). As of July 2025, the WHO and UNICEF’s Joint Reporting Form (JRF) reports that almost all vaccine’s in Ethiopia’s EPI schedule experience district-level stockouts during 2023 and 2024, although the exact locations and durations of these stockouts is not reported (39). We therefore posit that a combination of poor forecasting and handling practices, as well as vaccine and cold chain shortages likely explain these two findings. Thirdly, most facilities lacked a dedicated, detailed immunisation budget, and staff reported that funding shortages led to the suspension or cancellation of routine immunisation services. Other studies in Ethiopia have also reported disruption of service provision due to lack of funds, and of diversion of vaccination funds to other health priorities, particularly for outreach services in remote or hard-to-reach areas (14, 40, 41). Lastly, coordination with NGOs, local partners, and communities was reported at fewer than half of the facilities. Even in regions where such partnerships were more common, such as the Amhara and Oromia regions, the tangible benefits of these collaborations were not clearly reflected in service performance, raising questions about their adequacy and impact. We recommend that additional collaboration and partnerships with NGOs and communities, along with earmarked immunisation budgets at the frontline, should prioritise addressing vaccine and cold chain supply and management needs.

Nonetheless, we argue that, despite systemic challenges to vaccination, the dedication and commitment of overburdened and under-resourced vaccination staff underlie the strengths we identified in our assessment. Interventions to improve immunisation should ensure they do not further burden vaccination staff and should focus on addressing underlying systemic factors rather than superficial symptoms.

### Study strengths and limitations

We comprehensively assessed health facilities from both service providers’ and service recipients’ perspectives, enabling us to inform holistic interventions to reduce the number of ZD and UI children in the selected regions. In addition, the study highlights regional differences in organisational and facility capacity for immunisation service delivery, offering valuable insights into region-specific strengths and challenges that can guide targeted planning and resource allocation.

Our study had several methodological limitations that should be considered when interpreting the findings. Firstly, whilst our research documented the current state of immunisation services, the descriptive nature of the study design, and its reliance, to a large extent, on accounts from health workers, cannot establish causal relationships or determine the relative importance of various factors influencing service delivery. Secondly, in Oromia, we were unable to observe immunisation sessions or conduct caregiver exit interviews at all selected facilities. Upon arrival for data collection, we found that many immunisation sessions had already been conducted. Given that sessions are scheduled monthly, waiting for the next session was not feasible within the study timeline. This limitation may affect the representativeness of observational data and caregiver perspectives from facilities in Oromia. Thirdly, minor inconsistencies in denominators arose from skip-pattern errors during questionnaire administration. Some respondents were not asked certain questions they should have received, while others answered questions not intended for them. These variations led to slight differences in the number of respondents across indicators. However, the extent of missing or misapplied responses was small and is unlikely to materially affect the overall interpretation of findings or the study conclusions. Fourth, our study results are not directly generalisable to other districts in the study regions, or to other regions in Ethiopia; although our findings show suggest a mix of common systemic constraints and context-specific differences across regions and facilities, this indicates that while some challenges are broadly relevant for other similar settings, their manifestation and severity might vary. Finally, the WHO guide for conducting an EPI Review, whilst comprehensive in scope, does not lend itself well to academic or empirical assessment of routine immunisation services. The framework examines pillars independently, which limits the ability to distinguish between surface-level manifestations and underlying systemic problems. This compartmentalised approach obscures interconnections between different aspects of immunisation service delivery. Moreover, the framework ascribes roles and functions to specific levels within the health system, whereas these roles and functions may vary by and within regions.

## CONCLUSIONS

Routine immunisation services in the Amhara, Oromia, and Somali regions of Ethiopia demonstrate important strengths, including strong integration with nutrition services, use of outreach and defaulter-tracing strategies, and high caregiver satisfaction. Community support for immunisation services in Amhara was high. However, these positive features are undermined by significant implementation challenges rooted in systemic constraints. Chronic under-resourcing, particularly shortages of adequately trained vaccination staff, emerged as the principal driver of suboptimal service performance, compounded by supply interruptions, weak cold chain and logistical support, funding gaps, and limited coordination with stakeholders and communities. These interconnected constraints have led to inconsistent service delivery, insufficient efforts to reach ZD children and frequent cancellation of planned sessions and critical activities. We recommend further research and targeted interventions to address the chronic shortage of highly trained immunisation personnel. Interventions targeting other underlying drivers should be designed to avoid placing additional burdens on vaccination staff and instead prioritise addressing systemic root causes over superficial symptoms.

## DATA AVAILABILITY

Data will be made available on request. They cannot be shared publicly because they contain potentially identifying and sensitive participant information, and participants did not consent to public sharing of their data. Data are available from the LSHTM data officer

## COMPETING INTERESTS

The authors declare that they have no competing interests.

## FUNDING STATEMENT

This study was funded by a grant from GSK to Save the Children UK. The funders, other than co-authors listed, had no role in study design, data collection and analysis, decision to publish, or preparation of the manuscript.

## ACKNOWLEDGEMENTS

Our sincere gratitude goes to the study participants for their time and energy and we would like to extend our gratitude to the RESONATE Consortium, the Ministry of Health, Regional Health Bureaus (Amhara, Oromia and Somali), Zonal Health Departments, District Health Departments, Save the Children International field offices in Jijiga, Bale, Sekota, and Woldiya, Save the Children Ethiopia (Addis), and all health facilities included in this study for their collaboration during data collection and throughout the study. Thank you also to Professor Francesco Checchi and Dr Neha Singh for their technical guidance, and to Marco Ricco, Mortala Ndow, and Samy Ahmar for their leadership.

## SUPPLEMENTARY MATERIALS

Supplementary Material 1_STROBE Checklist

Supplementary Material 2_list of health facilities

## ABBREVIATIONS

AEFI: Adverse Event Following Immunisation
AFP: Acute flaccid paralysis
AHRI: Armauer Hansan Research Institute
cMYP: Ethiopia’s Comprehensive Multi-Year Plan
DTP: diphtheria, tetanus, pertussis
EPI: Expanded Program on Immunisation
GSK: GlaxoSmithKline
JRF: Joint Reporting Form
LSHTM: London School of Hygiene and Tropical Medicine
NGO: Non-governmental organisation
UI: Under-immunised
VPD: Vaccine preventable diseases
WHO: World Health Organization
ZD: Zero-dose

## Notes

### Competing Interest Statement

The authors have declared no competing interest.

### Author Declarations

LSHTM & AHRI ethics committees

## REFERENCES

1. World Health Organization. Vaccines and immunization Geneva: WHO; 2024 [Available from: https://www.who.int/health-topics/vaccines-and-immunization#tab=tab_1.

2. World Health Organization (Africa Region). Immunization Brazzaville: WHO Africa Region; 2018 [Available from: https://www.afro.who.int/health-topics/immunization.

3. World Health Organization. Immunization coverage Geneva: WHO; 2024 [Available from: https://www.who.int/news-room/fact-sheets/detail/immunization-coverage.

4. Gavi the Vaccine Alliance. Reaching zero-dose children Geneva: Gavi; 2024 [Available from: https://www.gavi.org/our-alliance/strategy/phase-5-2021-2025/equity-goal/zero-dose-children-missed-communities.

5. Gavi the Vaccine Alliance. 2024 global immunisation coverage estimates: understanding the picture in lower-income countries Geneva: Gavi; 2025 [Available from: https://www.gavi.org/news/media-room/2024-wuenic-immunisation-lower-income-countries.

6. United Nations Children’s Fund. Immunization data. New York, NY: UNICEF; 2024.

7. Biks G, Shiferie F, Tsegaye D, Asefa W, Alemayehu L, Wondie T, et al. High prevalence of zero-dose children in underserved and special setting populations in Ethiopia using a generalize estimating equation and concentration index analysis. BMC Public Health. 2024;24.

8. Geweniger A, Abbas KM. Childhood vaccination coverage and equity impact in Ethiopia by socioeconomic, geographic, maternal, and child characteristics. Vaccine. 2020;38(20):3627–38.

9. Sako S, Gilano G, Hailegebreal S. Determinants of childhood vaccination among children aged 12–23 months in Ethiopia: a community-based cross-sectional study. BMJ Open. 2023;13(3):e069278.

10. Haeuser E, Nguyen JQ, Rolfe S, Nesbit O, Fullman N, Mosser JF. Assessing Geographic Overlap between Zero-Dose Diphtheria-Tetanus-Pertussis Vaccination Prevalence and Other Health Indicators. Vaccines (Basel). 2023;11(4).

11. Yibeltal K, Tsegaye S, Zelealem H, Worku W, Demissie M, Worku A, et al. Trends, projection and inequalities in full immunization coverage in Ethiopia: in the period 2000-2019. BMC Pediatr. 2022;22(1):193.

12. Tilahun B, Mekonnen Z, Sharkey A, Shahabuddin A, Feletto M, Zelalem M, et al. What we know and don’t know about the immunization program of Ethiopia: a scoping review of the literature. BMC Public Health. 2020;20(1):1365.

13. Tadesse T, Getachew K, Assefa T, Ababu Y, Simireta T, Birhanu Z, et al. Factors and misperceptions of routine childhood immunization service uptake in Ethiopia: findings from a nationwide qualitative study. Pan Afr Med J. 2017;28:290.

14. Biks GA, Shiferie F, Tsegaye DA, Asefa W, Alemayehu L, Wondie T, et al. In-depth reasons for the high proportion of zero-dose children in underserved populations of Ethiopia: Results from a qualitative study. Vaccine: X. 2024;16:100454.

15. Guye AH, Nigussie T, Tesema M, Shambi DB, Diriba BS, Tefera EM, et al. Exploring barriers of childhood full vaccination among children living in Siraro District, West Arsi Zone, Oromia region, Ethiopia: A qualitative study. Frontiers in Pediatrics. 2023;Volume 11 – 2023.

16. World Health Organization. Quality immunization services: a planning guide. Geneva: WHO; 2022.

17. Shiferie F, Gebremedhin S, Andargie G, DelPizzo F, Belete K, Fenta TG. Spatial distribution of zero-dose children in Ethiopia: evidence for a targeted intervention from a large-scale cross-sectional evaluation survey. Front Pediatr. 2024;12:1337922.

18. World Health Organization. A guide for conducting an Expanded Programme on Immunization (EPI) Review. Geneva: WHO; 2018.

19. Asmare Atalell K, Asmare Techane M, Adugna Wubneh C, Tezera Assimamaw N, Mulualem Belay G, Tarik Tamir T, et al. Spatiotemporal distributions of immunization coverage in Ethiopia from 2000 to 2019. Vaccine. 2022;40(10):1413–20.

20. Ethiopian Public Health Institute (EPHI), Ministry of Health (MoH) [Ethiopia], ICF. Ethiopia Service Provision Assessment 2021–22 Final Report. Addis Ababa, Ethiopia, and Rockville, Maryland: EPHI, MoH and ICF; 2023.

21. Strengthening the reporting of observational studies in epidemiology (STROBE). STROBE Checklist Bern, Switzerland: University of Bern; 2024 [Available from: https://www.strobe-statement.org/checklists/.

22. World Health Organization. Training for mid-level managers (MLM). Module 4: supportive supervision. Geneva: WHO; 2008.

23. Endris BS, Fenta E, Getnet Y, Spigt M, Dinant G-J, Gebreyesus SH. Barriers and facilitators to the implementation of nutrition interventions at primary health care units of Ethiopia: A consolidated framework for implementation research. Maternal & Child Nutrition. 2023;19(1):e13433.

24. Assimamaw NT, Endalamaw A, Kelkay MM, Gonete AT, Terefe B, Zeleke KA. Maternal Satisfaction With Children’s Vaccination and Its Contributing Factors in Ethiopia: A Systematic Review and Meta-Analysis. International Journal of Pediatrics. 2024;2024(1):4213025.

25. Zeleke AM, Ferede YA, Abebe MT, Takele GA, Gonete YA, Tassew WC. Systematic Review and Metaanalysis of Parents’ Satisfaction with Childhood Vaccine Services and Associated Factors in Ethiopia. Nursing & Midwifery Research Journal. 2025;21(4):230–50.

26. Bihonegn A. 2024 23 January 2024. [cited 2026]. Available from: https://www.gavi.org/vaccineswork/how-locally-led-initiative-brought-vaccines-remote-villages-ethiopias-amhara.

27. Mulatu W. 2026 9 January 2026. [cited 2026]. Available from: https://www.unicef.org/ethiopia/stories/reaching-every-child-life-saving-vaccines.

28. Nigatu T, Abraham L, Willems H, Tilaye M, Tiruneh F, Gebru F, et al. The status of immunization program and challenges in Ethiopia: A mixed method study. Sage Open Medicine. 2024;12:20503121241237115.

29. Ministry of Health – Ethiopia. Ethiopia National Expanded Program on Immunization: Comprehensive Multi-Year Plan (2021 – 2025) Addis Ababa: Ministry of Health – Ethiopia; 2021.

30. Ministry of Health – Ethiopia, Hawassa University, University of Godar, Jimma University, Haromaya University, University AA. National Immunisation Programme Evaluation Research in Ethiopia. 2024.

31. Daka DW, Yeheyis T, Amare G, Kiflie Y, Abera A, Gutema K, et al. Immunization data management practices and data quality in Ethiopia. Archives of Public Health. 2025;83(1):265.

32. Lakew GA, Wassie E, Ademe A, Fenta A, Wube S, Werede M, et al. Status of surveillance and routine immunization performances in Amhara Region, Ethiopia: findings from in-depth peer review. Pan Afr Med J. 2017;27(Suppl 2):6.

33. Duguma D, Belete H, Teshome Y, Mohammed T, Asfaw A, Bezabih K, et al. Effectiveness of PHCU interventions and enhanced headcount to address zero dose and under-immunized children in pastoralist communities: experience from Afar and Somali regions, Ethiopia. BMC Public Health. 2025;26(1):316.

34. Amare AT, Toni AT, Mekonnen ZA, Endehabtu BF, Tilahun BC. Effectiveness and Feasibility of Using Local Medical Universities for Capacity Building to Improve the Immunization Program in Ethiopia: Quasi-Experimental Study. J Multidiscip Healthc. 2021;14:9–19.

35. Gebretnsae H, Hadgu T, Ayele B, Gebre-egziabher E, Woldu M, Tilahun M, et al. Knowledge of vaccine handlers and status of cold chain and vaccine management in primary health care facilities of Tigray region, Northern Ethiopia: Institutional based cross-sectional study. PLOS ONE. 2022;17(6):e0269183.

36. Manyazewal T, Mekonnen A, Demelew T, Mengestu S, Abdu Y, Mammo D, et al. Improving immunization capacity in Ethiopia through continuous quality improvement interventions: a prospective quasi-experimental study. Infectious Diseases of Poverty. 2018;7(1):119.

37. Jembire T, editor Strengthening Expanded Program for Immunization (EPI) through facility based supportive supervision in pastoralist and hard-to-reach part of Ethiopia: the experience of CORE Group Ethiopia. APHA 2022 Annual Meeting and Expo; 2022: APHA.

38. Gebremedhin S, Shiferie F, Tsegaye DA, Alemayehu WA, Wondie T, Zeleke S, et al. Perspectives on the Performance of the Ethiopian Vaccine Supply Chain and Logistics System after the Last Mile Delivery Initiative: A Phenomenological Study. Am J Trop Med Hyg. 2024;110(5):1029–38.

39. Vaccine supply and logistics – Ethiopia. In: (JRF) WUJRFoI, editor. https://immunizationdata.who.int/global/wiise-detail-page/vaccine-supply-and-logistics?ISO_3_CODE=ETH&YEAR=.

40. Addis M, Mekonnen W, Estifanos AS. Health system barriers to the first dose of measles immunization in Ethiopia: a qualitative study. BMC Public Health. 2024;24(1):665.

41. Wodajo GG, Berheto TM, Telila HK, Lemu YK. Challenges and enablers in measles vaccination implementation in Ethiopia: Insights from a qualitative study. PLOS Global Public Health. 2025;5(7):e0004859.

